# Associations of tau, amyloid-β, α-synuclein and TDP-43 pathologies with cholinergic basal forebrain atrophy in Alzheimer’s and Lewy body disease

**DOI:** 10.64898/2026.11.29.26369228

**Authors:** Ahmed Negida, Mohamed Elnagdy, Alzheimer’s Disease Neuroimaging Initiative

## Abstract

**Objective:** The cholinergic basal forebrain degenerates in Alzheimer’s and Lewy body disease, in which amyloid-β, tau, α-synuclein and TDP-43 pathology often coexist. We asked which pathology is associated with basal forebrain atrophy when all are considered together.

**Methods:** We measured basal forebrain volume on repeated magnetic resonance imaging in 2,968 participants. In 1,276 Alzheimer’s Disease Neuroimaging Initiative participants, models entered cerebrospinal fluid α-synuclein seeding status with amyloid-β and tau measured in cerebrospinal fluid, plasma or positron emission tomography. In 734 autopsied National Alzheimer’s Coordinating Center participants, neuropathology stages, including TDP-43, were entered together. Parkinson’s Precision Medicine Initiative participants served for replication, and models were repeated in clinical Alzheimer’s disease.

**Results:** In life, each standard deviation higher cerebrospinal fluid phosphorylated tau 181 was associated with faster atrophy (−1.47 mm³ per year; 95% confidence interval −1.86 to −1.09). Plasma phosphorylated tau 217, tau positron emission tomography and lower cerebrospinal fluid amyloid-β42 showed the same association. α-Synuclein seeding was associated with smaller baseline volume and, less consistently, with faster atrophy. At autopsy, Braak stage, Lewy body stage and amygdala TDP-43 were each associated with smaller volume. Tau associations were larger in clinical Alzheimer’s disease. In Parkinson’s disease, α-synuclein seeding was associated with smaller volume, but cerebrospinal fluid amyloid-β42 and phosphorylated tau 181 were not.

**Interpretation:** Tau was the pathology most consistently associated with faster basal forebrain atrophy. α-Synuclein seeding and TDP-43 were associated mainly with smaller volume at enrollment. Basal forebrain studies and anti-tau trials should account for the relationship between tau and cholinergic basal forebrain degeneration.

## Introduction

The nucleus basalis of Meynert (Ch4) is the main source of cholinergic input to the cerebral cortex ^1^. Its neurons degenerate in Alzheimer’s disease (AD) ^2^ and in Lewy body disease, including Parkinson’s disease with dementia ^3^ (reviewed in ^4^), and within Ch4 the posterior and anterolateral sectors show the greatest and most consistent neuronal loss in AD (reviewed in ^4^). These pathologies often coexist: α-synuclein pathology was present in 41% and 55% of autopsied people with intermediate and high AD neuropathologic change, respectively, in one large series ^5^, and most people with dementia in a community autopsy cohort had more than one diagnosis ^6^. Which of the coexisting pathologies is associated with loss of the cholinergic basal forebrain (BF) is therefore a practical question for BF imaging and for cholinergic treatment trials.

Magnetic resonance imaging (MRI) maps derived from post-mortem histology allow the volume of the cholinergic BF and of its subdivisions to be measured in living people ^7^, and BF volume is reduced in AD and in its pre-dementia stage, most in its posterior part ^7^. Its pathological correlates have been studied one marker at a time. Smaller nucleus basalis or BF volume has been associated cross-sectionally with cerebrospinal fluid (CSF) α-synuclein seed amplification assay (SAA) positivity ^8^, amyloid positron emission tomography (PET) ^9^, tau PET ^10^ and abnormal CSF phosphorylated tau (p-tau) ^11^. Longitudinally, greater nucleus basalis or BF loss has been reported with an abnormal CSF p-tau to amyloid-β ratio ^12^, high amyloid ^13^ and higher plasma total tau ^14^, but not with high CSF p-tau in a German multicenter cohort ^15^, nor with becoming amyloid positive during follow-up ^16^. In autopsy cohorts with MRI before death, posterior BF volume was smallest with mixed AD and Lewy body pathology ^17^, and BF volume was reduced with limbic transactive response DNA-binding protein of 43 kDa (TDP-43) pathology, as with AD pathology, in one cohort ^18^ and did not differ between AD, limbic TDP-43 and mixed pathology in another ^19^. These autopsy studies used a single scan. In a systematic search, we found no study that tested amyloid-β, tau and α-synuclein together, or autopsy pathology, against the rate of BF atrophy.

We asked whether amyloid-β, tau and α-synuclein pathology are each associated with smaller BF volume and with faster BF atrophy when they are considered together. We examined this with two kinds of evidence: pathology measured in life with CSF, plasma and PET markers, and pathology rated at autopsy in people scanned before death, which also allowed TDP-43 to be examined. We then asked whether the associations hold in people with clinical AD and in people with Parkinson’s disease (PD).

## Methods

### Design and participants

This was a longitudinal observational study of three large multicenter cohorts (Fig 1), reported following the STROBE guideline. Further methodological references are given in the Supplementary Methods.

**Figure 1.**
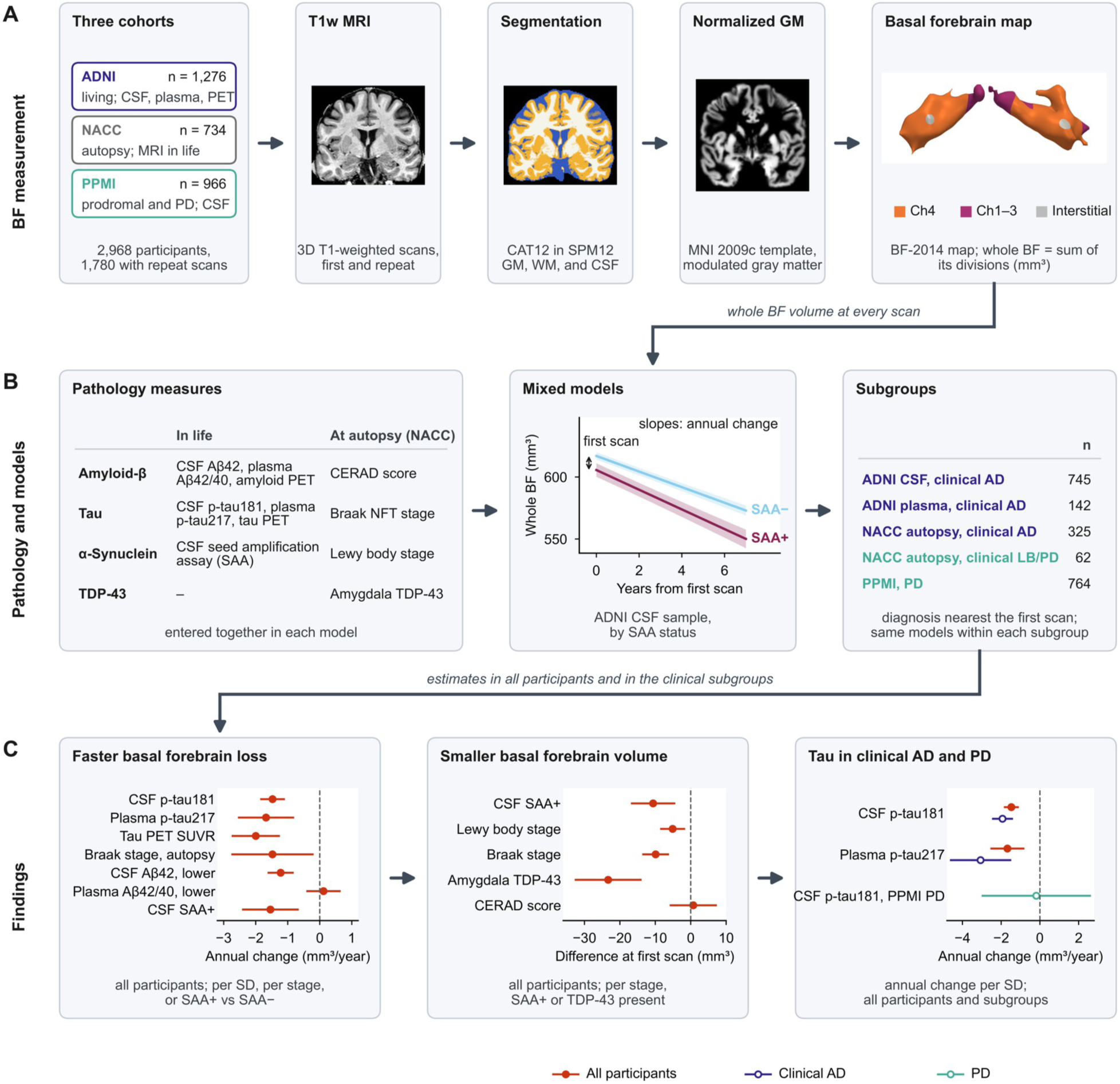
Study design and main findings. (A) Basal forebrain measurement. T1-weighted scans from ADNI, NACC (autopsied participants) and PPMI were segmented with CAT12 and normalized to the MNI ICBM 2009c template with modulation; basal forebrain (BF) volume is the modulated gray matter within the BF-2014 map. The 3D render, seen from above (anterior at the top), shows Ch4 (orange), Ch1–3 (purple) and the interstitial nuclei (gray) at the lowest display threshold that keeps each side connected (smoothed summed weight 0.20), so it looks larger than the measured volume. Example images are from an open-dataset scan, not a participant. (B) Pathology and models. In-life markers (amyloid-β, tau and α-synuclein in CSF, plasma or PET) and autopsy stages (amyloid-β, tau, α-synuclein and TDP-43 in NACC) were entered together in each sample. Mixed models estimated baseline volume and its annual change (inset: ADNI trajectories by CSF SAA status, as in *Fig 4A*), and were repeated in the clinical subgroups (Alzheimer’s disease [AD], Lewy body disease [LB] or Parkinson’s disease [PD]), assigned from the diagnosis nearest the first scan. (C) Main findings: estimates with 95% CIs (as in *Figures 2 and 3*) for annual change and baseline volume in all participants, and for tau and annual change in the in-life subgroups. Estimates are per SD of a continuous marker, per stage, or for SAA positivity or TDP-43 presence. Abbreviations: ADNI, Alzheimer’s Disease Neuroimaging Initiative; CAT12, Computational Anatomy Toolbox; CERAD, Consortium to Establish a Registry for Alzheimer’s Disease; GM, gray matter; NACC, National Alzheimer’s Coordinating Center; NFT, neurofibrillary tangle; PPMI, Parkinson’s Precision Medicine Initiative; SAA, seed amplification assay; SUVR, standardized uptake value ratio; T1w, T1-weighted.

All contributing ADNI and PPMI sites and NACC Alzheimer’s Disease Research Centers obtained Institutional Review Board approval for participant enrollment. Participants or their legally authorized representatives provided written informed consent. This study used de-identified data obtained under data use agreements with ADNI, NACC and PPMI; no new data were collected, and no participants were contacted. The study was conducted in accordance with the Declaration of Helsinki.

The Alzheimer’s Disease Neuroimaging Initiative (ADNI) follows cognitively unimpaired older adults and people with mild cognitive impairment (MCI) or AD dementia ^20^. From ADNI, we included 1,288 participants with a conclusive CSF SAA result and at least two usable T1-weighted scans spanning at least one year: 1,249 with CSF markers (the primary sample), 340 with plasma markers and 381 with amyloid and tau PET. The National Alzheimer’s Coordinating Center (NACC) collects standardized clinical data from the Alzheimer’s Disease Research Centers (ADRCs) ^21^ and neuropathology on a common form. From NACC, we included autopsied participants with a usable T1-weighted scan before death. Those with at least two usable scans spanning at least one year before death formed the repeat-scan sample. The Parkinson’s Precision Medicine Initiative (PPMI) follows people with PD and its prodromal stages ^22,23^. From PPMI, we included prodromal participants (rapid eye movement sleep behavior disorder, hyposmia or genetic risk) with a conclusive CSF SAA result, CSF amyloid-β42 and p-tau181, and at least two usable scans spanning at least one year (replication sample), and participants enrolled with PD who had an SAA result, CSF amyloid-β42 and p-tau181, and at least one usable scan (PD sample). NACC participants who were also enrolled in ADNI, identified by matching scan dates and brain volumes, were excluded from the primary NACC analyses (Supplementary Methods).

### Clinical subgroups

Clinical diagnosis was taken from the assessment nearest the first analyzed scan, within 365 days, without readjudication. The clinical AD subgroup comprised ADNI participants with MCI or dementia due to Alzheimer’s disease. The PD subgroup comprised the PPMI participants enrolled with PD (Supplementary Methods). In NACC, autopsied participants were grouped in the same way into clinical AD and clinical Lewy body disease or PD (PD at any cognitive stage, or MCI or dementia with Lewy bodies).

### MRI and BF volumetry

All T1-weighted MRI scans were segmented one scan at a time with the Computational Anatomy Toolbox (CAT12) for SPM12 ^24^. The BF-2014 map, derived from post-mortem histology and MRI ^7^, was transferred to each participant’s space with symmetric diffeomorphic registration through the MNI ICBM 2009c template, and BF volume, the primary outcome, was the sum of modulated gray matter within the map (Ch1–3, Ch4 and the interstitial nuclei). Its two cholinergic divisions, Ch4 (nucleus basalis of Meynert) and Ch1–3 (medial septum and diagonal band), were secondary outcomes. Scans failing CAT12 quality control were excluded. Hippocampal volume, a comparison region, came from FreeSurfer with ComBat harmonization in ADNI and from CAT12 in NACC, and total gray matter volume from CAT12.

### Pathology measures

Each pathology was measured in life and at autopsy (Fig 1B). Amyloid-β was measured as CSF amyloid-β42, plasma amyloid-β42/40 and amyloid PET in life, and as CERAD score at autopsy. Tau was measured as CSF p-tau181, plasma p-tau217 and tau PET in life, and as Braak stage at autopsy. α-Synuclein was measured as CSF seeding activity in life and as Lewy body stage at autopsy, and TDP-43 as amygdala TDP-43 at autopsy. In ADNI, CSF α-synuclein seeding was measured by Amprion with a seed amplification assay ^25^, which detected any Lewy body pathology with a sensitivity of 79% against autopsy in ADNI ^25^. CSF amyloid-β42 and p-tau181 (Roche Elecsys) and plasma p-tau217 and amyloid-β42/40 (Fujirebio Lumipulse) were measured by the ADNI Biomarker Core. Amyloid and tau PET came from the harmonized files of the Alzheimer’s Disease Sequencing Project Phenotype Harmonization Consortium (ADSP-PHC) ^26^: amyloid as Centiloids, positive at 25 Centiloids or higher (the ADSP-PHC threshold) ^27^, and tau as the flortaucipir meta-temporal standardized uptake value ratio (SUVR).

At autopsy, neuropathology was rated on the NACC form by the contributing centers following National Institute on Aging–Alzheimer’s Association guidelines ^28^: Braak neurofibrillary tangle stage ^29^, Consortium to Establish a Registry for Alzheimer’s Disease (CERAD) neuritic plaque score ^30^, Thal amyloid phase, Lewy body stage (none, brainstem, limbic or amygdala-predominant, neocortical) ^31^, amygdala TDP-43, vascular pathology, hippocampal sclerosis and cerebral amyloid angiopathy.

In PPMI, CSF SAA was also measured by Amprion ^22^, and CSF amyloid-β42 and p-tau181 were measured at the University of Pennsylvania with Roche Elecsys immunoassays (projects 125 and 159) or at the National Centralized Repository for Alzheimer’s Disease and Related Dementias (NCRAD), Indiana University, with Fujirebio Lumipulse immunoassays (project 283). PPMI CSF values were standardized within each project. Continuous markers were expressed per standard deviation (SD), after log transformation of fluid markers and tau PET SUVR, with amyloid-β42 and amyloid-β42/40 reversed so that higher values indicate more amyloid pathology. Timing windows and value limits are given in the Supplementary Methods and Supplementary Table S1.

### Statistical analysis

The same approach was used in every sample. All pathologies measured in a sample were entered together in one model, so that each estimate is adjusted for the others. Each model estimated two differences: in baseline BF volume (at the first scan) and in the BF atrophy rate (annual change), per SD of a continuous marker, per stage or for a positive result. BF volume over time was modeled with linear mixed models with random intercepts and slopes. In life, the two primary models entered SAA status, amyloid-β and tau measured in CSF (CSF model) or in plasma (plasma model), each with its interaction with time, adjusted for age and diagnosis (each with its interaction with time), sex, apolipoprotein E (APOE) ε4 carrier status, total intracranial volume, field strength and manufacturer. Holm adjustment was applied to the six marker-by-time terms of these two models. A third model used amyloid and tau PET in the same form (PET model).

At autopsy, Braak stage, CERAD score, Lewy body stage and vascular pathology were entered together, adjusted for age, sex, total intracranial volume, scan-to-death interval and field strength. Baseline volume was modeled with linear regression and standard errors clustered by center, and the atrophy rate with a mixed model, with Holm adjustment across the four pathology-by-time terms. Amygdala TDP-43 was added in the participants in whom it was rated, and each pathology was also analyzed alone. In PPMI, the replication and PD samples were analyzed with mixed models of the same form as the in-life models (covariates in the Supplementary Methods).

The primary in-life models were refitted in the clinical AD subgroup, with cognitive stage (cognitively unimpaired, MCI or dementia) in place of diagnosis and Holm adjustment within the subgroup. The autopsy models were refitted in each NACC clinical group, with Holm adjustment within the group, and a pathology-by-group term estimated the difference between the groups. The atrophy rate was not estimated in the clinical Lewy body group, because only 6 of its 66 participants had repeat scans. We compared each marker’s association with BF volume with its association with hippocampal and total gray matter volume. Sensitivity analyses repeated the primary models in participants scanned only at 3 T, by cognitive status and with inverse-probability-of-retention weights for dropout, and for Ch4 and Ch1–3 volume (Supplementary Methods). Mixed models used all available scans, and participants missing an exposure or covariate were excluded from that model. Mixed models were fitted with the R packages lme4 and lmerTest, and other analyses in Python. Estimates are reported with 95% confidence intervals (CIs).

## Results

### Study participants

In total, 2,968 participants contributed to at least one analysis, 1,780 of them with repeat scans: 1,276 in ADNI, 734 in NACC and 966 in PPMI, with 8 participants enrolled in both ADNI and NACC counted once (Table 1; Supplementary Figure S1). The ADNI CSF sample comprised 1,249 participants (mean age 72.7 years; 23.3% SAA positive; median MRI follow-up 3.1 years), 745 of whom (59.6%) had clinical AD. The NACC autopsy sample comprised 723 participants scanned a median of 5.5 years before death, 176 of whom had repeat scans. Of the 723, 332 had clinical AD and 66 had clinical Lewy body disease or PD. PPMI contributed 202 prodromal participants with repeat scans and 764 participants with PD, 126 of whom had repeat scans.

**Table 1.** Participant characteristics at the first MRI scan, by analysis sample.

| **Characteristic** | **ADNI CSF** | **ADNI plasma** | **ADNI tau PET** | **NACC autopsy, baseline scan** | **NACC autopsy, repeat scans** | **PPMI prodromal** | **PPMI PD** |
|---|---|---|---|---|---|---|---|
| Participants, n | 1,249 | 340 | 381 | 723 | 176 | 202 | 764 |
| Age at first scan, years, mean (SD) | 72.7 (7.1) | 72.5 (6.9) | 70.7 (6.6) | 74.9 (11.6) | 72.7 (13.2) | 65.6 (6.8) | 62.9 (9.6) |
| Women, n (%) | 589 (47.2) | 161 (47.4) | 201 (52.8) | 306 (42.3) | 87 (49.4) | 113 (55.9) | 287 (37.6) |
| Education, years, mean (SD) | 16.3 (2.6) | 16.4 (2.4) | 16.5 (2.4) | 15.3 (3.3) | 14.8 (3.3) | – | – |
| APOE ε4 carriers, n (%) | 562 (45.0) | 145 (42.6) | 154 (40.4) | 312 (45.0) [n = 693] | 72 (42.9) [n = 168] | 52 (26.0) [n = 200] | 187 (24.8) [n = 755] |
| Cognitively unimpaired, n (%) | 456 (36.5) | 152 (44.7) | 197 (51.7) | 154 (24.4) [n = 632] | – | – | – |
| Cognitively impaired, not MCI, n (%) | – | – | – | 12 (1.9) [n = 632] | – | – | – |
| Mild cognitive impairment, n (%) | 507 (40.6) | 124 (36.5) | 132 (34.6) | 138 (21.8) [n = 632] | – | – | – |
| Dementia, n (%) | 286 (22.9) | 64 (18.8) | 52 (13.6) | 328 (51.9) [n = 632] | – | – | – |
| Clinical AD, n (%) | 745 (59.6) | 142 (41.8) | 171 (44.9) | 335 (46.3) | 56 (31.8) | 0 (0.0) | 0 (0.0) |
| Clinical Lewy body disease or PD, n (%) | 0 (0.0) | 0 (0.0) | 0 (0.0) | 66 (9.1) | 6 (3.4) | 0 (0.0) | 764 (100.0) |
| CSF α-synuclein SAA positive, n (%) | 291 (23.3) | 78 (22.9) | 69 (18.1) | – | – | 81 (40.1) | 706 (92.4) |
| Amyloid positive, n (%) | 635 (52.3) [n = 1,214] | 163 (49.7) [n = 328] | 165 (43.3) | – | – | – | – |
| Scan-to-death interval, years, median (IQR) | – | – | – | 5.5 (2.9–8.3) | 9.1 (6.1–12.2) | – | – |
| Braak NFT stage V–VI, n (%) | – | – | – | 366 (51.5) [n = 711] | 77 (44.0) [n = 175] | – | – |
| Any Lewy body pathology, n (%) | – | – | – | 278 (38.6) [n = 721] | 63 (35.8) | – | – |
| Amygdala TDP-43, n (%) of assessed | – | – | – | 151 (32.1) [n = 470] | 41 (33.3) [n = 123] | – | – |
| MRI scans per participant, median (IQR) | 5 (3–6) | 3 (2–5) | 3 (2–7) | – | 2 (2–3) | 2 (2–2) | 1 (1–1) |
| MRI follow-up, years, median (IQR) | 3.1 (2.0–5.7) | 3.2 (2.1–4.4) | 4.1 (2.3–6.6) | – | 3.1 (2.1–5.8) | 2.1 (1.1–4.0) | 1.3 (1.0–2.2) [n = 126] |
| BF volume at first scan, mm<sup>3</sup>, mean (SD) | 614.4 (70.1) | 620.2 (67.9) | 626.5 (64.5) | 576.7 (74.4) | 598.2 (72.2) | 649.5 (67.4) | 658.9 (66.8) |

*Abbreviations: AD = Alzheimer's disease; ADNI = Alzheimer's Disease Neuroimaging Initiative; APOE = apolipoprotein E; BF = basal forebrain; CSF = cerebrospinal fluid; IQR = interquartile range; MRI = magnetic resonance imaging; NACC = National Alzheimer's Coordinating Center; NFT = neurofibrillary tangle; PD = Parkinson's disease; PET = positron emission tomography; PPMI = Parkinson's Precision Medicine Initiative; SAA = seed amplification assay; SD = standard deviation; TDP-43 = TAR DNA-binding protein 43. Samples overlap within ADNI. NACC samples exclude participants linked to ADNI. Bracketed n: participants with data when fewer than the sample. Clinical status in ADNI from the diagnosis nearest the CSF SAA sample (ADNI CSF and tau PET) or the plasma sample (ADNI plasma), within 365 days, and in NACC from the visit nearest the scan. Clinical AD: MCI or dementia due to Alzheimer's disease. Clinical Lewy body disease or PD: PD at any cognitive stage, or MCI or dementia with Lewy bodies. Both from the diagnosis nearest the first scan, within 365 days. PPMI PD: participants enrolled with PD who had SAA, CSF amyloid-β42 and p-tau181 at the first scan; MRI follow-up is given for the 126 with repeat scans. Amyloid status from PET within 2 years of the SAA sample, otherwise CSF. BF volume not adjusted for head size. –, not available or not applicable.*

In the CSF model, BF volume of an SAA-negative participant with average amyloid-β42 and p-tau181 changed by −6.30 mm³ per year (95% CI [−6.72, −5.88]). The estimates below are differences in this atrophy rate, or in baseline volume. Table 2 gives the main estimate for each pathology, Fig 2 all in-life estimates, Fig 3 the autopsy estimates and Fig 4 the trajectories.

**Figure 2.**
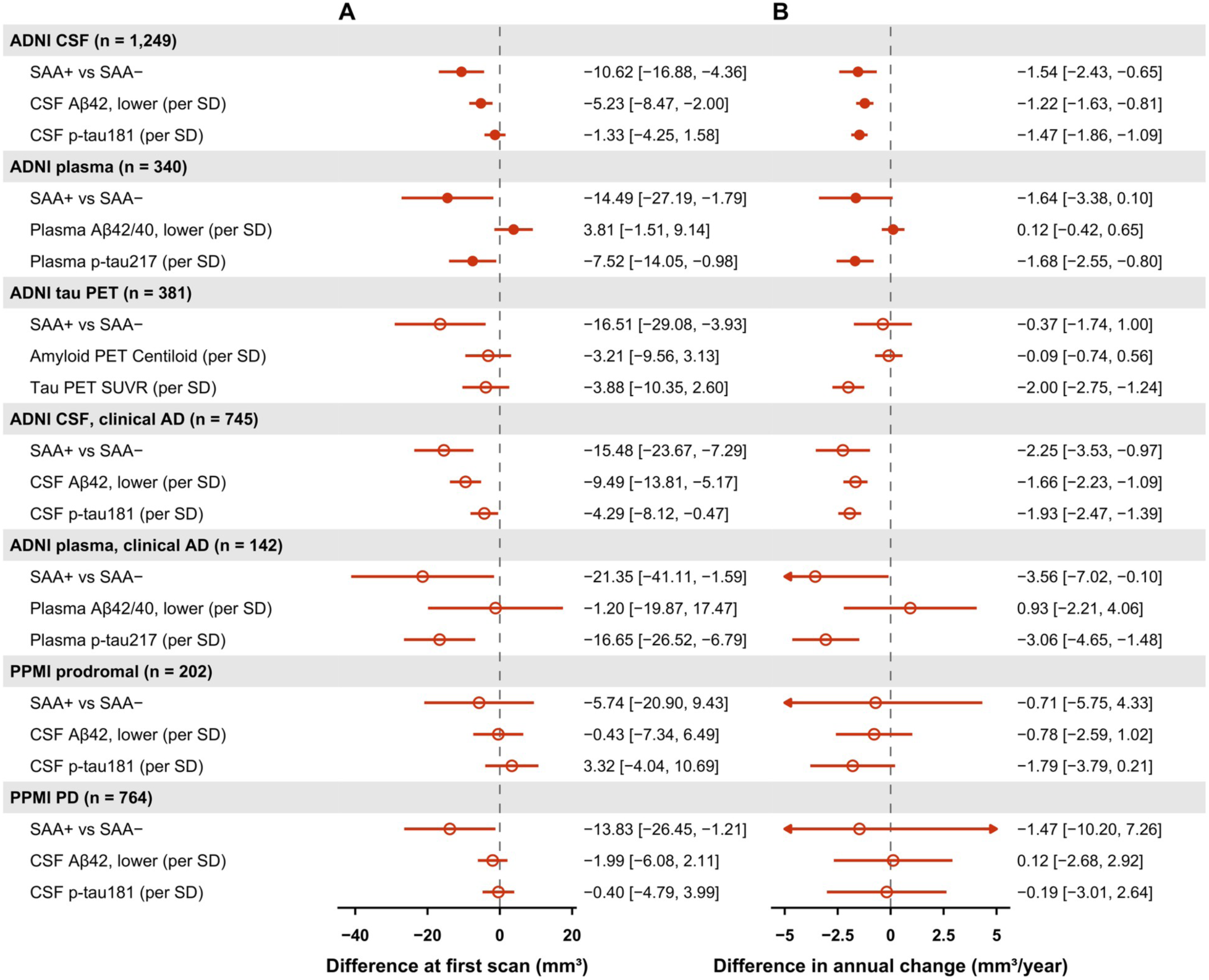
In-life amyloid-β, tau and α-synuclein markers and basal forebrain (BF) volume. Difference in baseline volume (first scan; A) and in annual change (B), with markers entered together in each sample. Continuous markers are per SD (amyloid-β reversed, so higher values mean more amyloid); SAA is positive versus negative. Filled symbols, primary ADNI models. Open symbols, the tau PET model, the clinical Alzheimer’s disease (AD) subgroup (MCI or dementia due to Alzheimer’s disease) and the PPMI prodromal and Parkinson’s disease (PD) samples. Panel b is cut at ±5 mm³/year; arrows mark intervals that extend beyond it. Error bars are 95% CIs.

**Figure 3.**
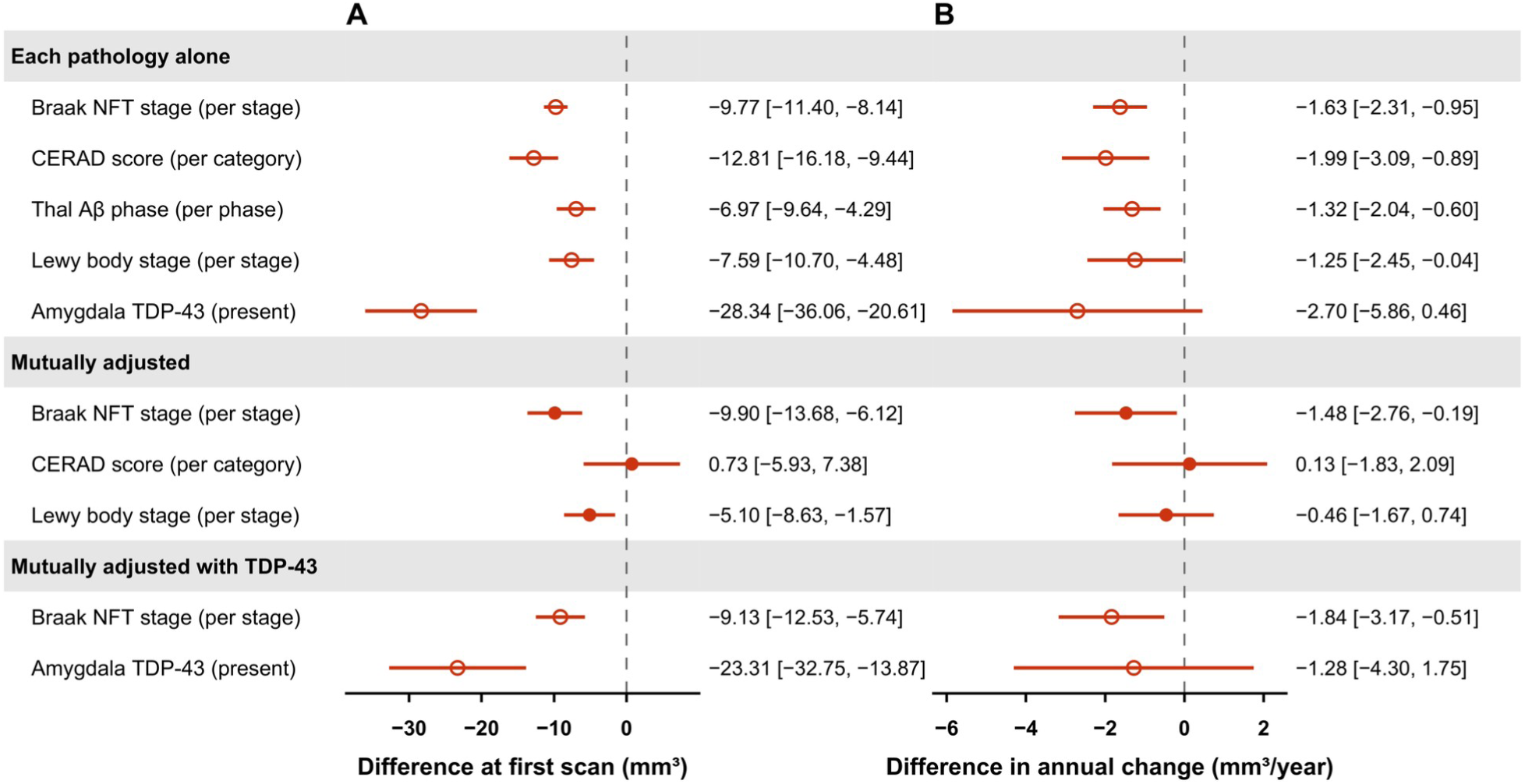
Neuropathology at autopsy and basal forebrain (BF) volume. Difference in baseline volume (first scan; A) and in annual change (B), per pathology stage or category. Filled symbols: pathologies entered together, without participants linked to ADNI (primary). Open symbols: each pathology alone, and the model adding amygdala TDP-43 (assessed in a subset); both include participants linked to ADNI. Error bars are 95% CIs.

**Figure 4.**
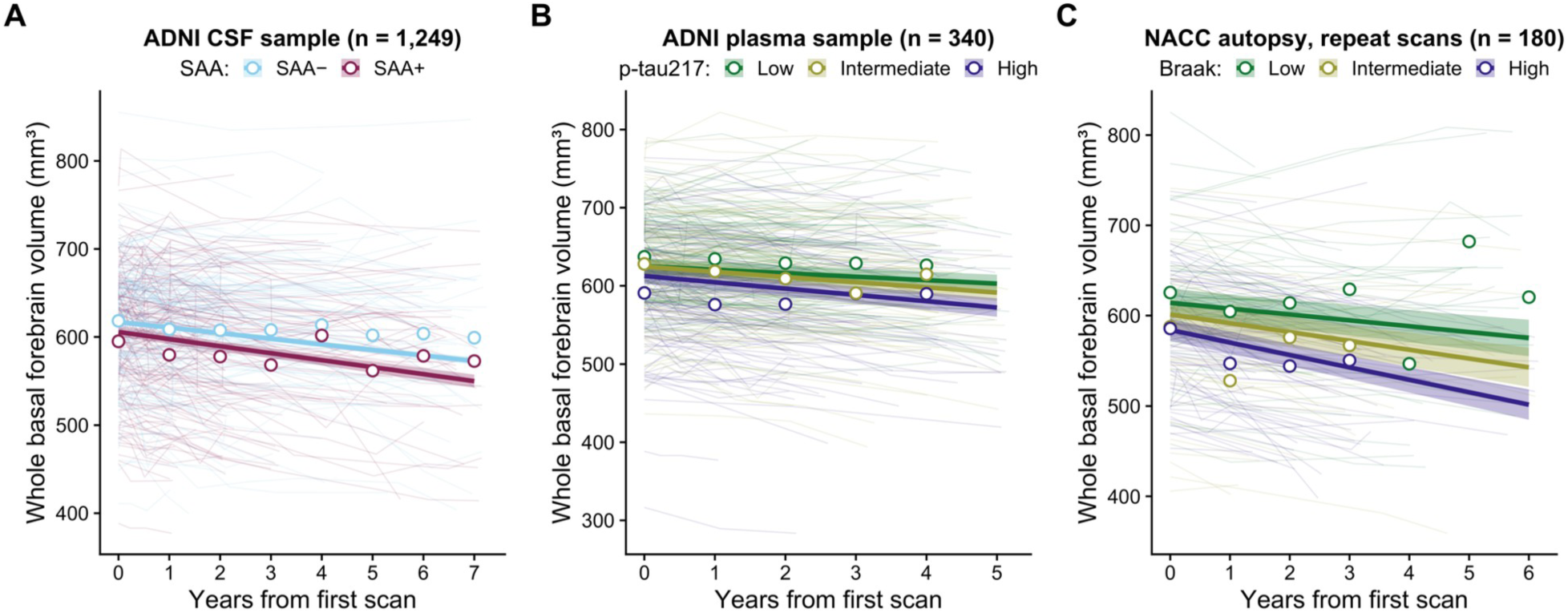
Basal forebrain (BF) trajectories. Model-estimated mean BF volume (lines, 95% CI bands) at mean covariate values by (A) CSF SAA status in ADNI, (B) plasma p-tau217 tertile in ADNI and (C) Braak stage group at autopsy in NACC (Low, 0–II; Intermediate, III–IV; High, V–VI), in all autopsied participants with repeat scans and a Braak stage, including those linked to ADNI. Panel headers give the sample and number plotted. Open circles are observed annual means with at least 20 (ADNI) or 10 (NACC) participants. In ADNI, observed means from year 4 onward lie mostly above the model lines, consistent with selective retention of participants with larger volumes; NACC means rest on few participants. Thin lines are individual trajectories (up to 150 per group, randomly sampled).

**Table 2.** Main estimate for each pathology, with the pathologies of each sample entered together.

| **Pathology and measure** | **Sample (n; n with repeat scans)** | **Baseline BF volume, mm<sup>3</sup> [95% CI]** | **BF atrophy rate, mm<sup>3</sup> per year [95% CI]** |
|---|---|---|---|
| **Tau** |  |  |  |
| CSF p-tau181, per SD | ADNI CSF (1,249) | −1.33 [−4.25, 1.58] | −1.47 [−1.86, −1.09] * |
| Plasma p-tau217, per SD | ADNI plasma (340) | −7.52 [−14.05, −0.98] | −1.68 [−2.55, −0.80] * |
| Tau PET SUVR, per SD | ADNI PET (381) | −3.88 [−10.35, 2.60] | −2.00 [−2.75, −1.24] |
| Braak stage, per stage | NACC autopsy (696; 173) | −9.90 [−13.68, −6.12] | −1.48 [−2.76, −0.19] |
| **Amyloid-β** |  |  |  |
| CSF amyloid-β42, lower, per SD | ADNI CSF (1,249) | −5.23 [−8.47, −2.00] | −1.22 [−1.63, −0.81] * |
| Plasma amyloid-β42/40, lower, per SD | ADNI plasma (340) | 3.81 [−1.51, 9.14] | 0.12 [−0.42, 0.65] |
| Amyloid PET Centiloid, per SD | ADNI PET (381) | −3.21 [−9.56, 3.13] | −0.09 [−0.74, 0.56] |
| CERAD score, per category | NACC autopsy (696; 173) | 0.73 [−5.93, 7.38] | 0.13 [−1.83, 2.09] |
| **α-Synuclein** |  |  |  |
| SAA positive | ADNI CSF (1,249) | −10.62 [−16.88, −4.36] | −1.54 [−2.43, −0.65] * |
| Lewy body stage, per stage | NACC autopsy (696; 173) | −5.10 [−8.63, −1.57] | −0.46 [−1.67, 0.74] |
| **TDP-43** |  |  |  |
| Amygdala TDP-43, present | NACC autopsy (464; 122) | −23.31 [−32.75, −13.87] | −1.28 [−4.30, 1.75] |

*Estimates are differences in baseline BF volume (first scan) and in the BF atrophy rate (annual change), per SD of a continuous marker (amyloid-β reversed, so higher values mean more amyloid), per neuropathological stage or category, or for a positive versus negative result. In ADNI, SAA, amyloid-β and tau were entered together. Estimates in other samples and subgroups are in Fig 2 and the Supplementary Tables. In NACC, Braak stage, CERAD score, Lewy body stage and vascular pathology were entered together, and amygdala TDP-43 was added in the participants rated for it. \* Holm-adjusted p < 0.05 across the six rate terms of the two primary models (CSF and plasma). The Braak stage rate estimate had a Holm-adjusted p of 0.099 across the four autopsy rate terms. Abbreviations: ADNI = Alzheimer's Disease Neuroimaging Initiative; BF = basal forebrain; CERAD = Consortium to Establish a Registry for Alzheimer's Disease; CI = confidence interval; CSF = cerebrospinal fluid; NACC = National Alzheimer's Coordinating Center; PET = positron emission tomography; SAA = seed amplification assay; SD = standard deviation; SUVR = standardized uptake value ratio.*

### Faster BF atrophy

Tau was the pathology most consistently associated with faster BF atrophy (Table 2). With amyloid-β and α-synuclein seeding in the model, each SD higher CSF p-tau181 was associated with faster atrophy (−1.47 mm³ per year (95% CI [−1.86, −1.09]), Holm *p* < 0.001). Plasma p-tau217 and tau PET gave similar estimates (Supplementary Tables S2 and S3). At autopsy, Braak stage was associated with faster atrophy when analyzed alone (−1.63 mm³ per year (95% CI [−2.31, −0.95])). With CERAD score in the model, the estimate was similar but did not survive Holm adjustment (Supplementary Tables S4 and S5; Figures 3 and 4).

Amyloid-β associations were less consistent. Lower CSF amyloid-β42 was associated with faster atrophy (−1.22 mm³ per year (95% CI [−1.63, −0.81])), but plasma amyloid-β42/40 and amyloid PET were not, nor was CERAD score once Braak stage was in the model. α-Synuclein seeding was associated with faster atrophy in the CSF model only (−1.54 mm³ per year (95% CI [−2.43, −0.65])). Lewy body stage and TDP-43 were not associated with the atrophy rate. In PPMI prodromal participants, no marker was significantly associated with the atrophy rate (Supplementary Table S6).

### Smaller BF volume

Smaller baseline BF volume was associated with all four pathologies, most strongly with α-synuclein seeding and TDP-43 (Table 2). For tau, higher Braak stage and plasma p-tau217 were associated with smaller volume, and for amyloid-β, lower CSF amyloid-β42. The other tau and amyloid-β measures were not significantly associated with baseline volume.

SAA positivity was associated with smaller volume in the CSF model (−10.62 mm³ (95% CI [−16.88, −4.36])), with similar estimates in the plasma model and in participants with PD. At autopsy, each higher Lewy body stage was associated with smaller volume (−5.10 mm³ (95% CI [−8.63, −1.57])), and amygdala TDP-43 with a larger difference (−23.31 mm³ (95% CI [−32.75, −13.87])). With TDP-43 in the model, the Lewy body stage association was no longer significant.

### Clinical subgroups

In clinical AD, the associations with faster atrophy were larger than in all participants (Fig 2; Supplementary Table S7). For example, each SD higher CSF p-tau181 was associated with −1.93 mm³ per year (95% CI [−2.47, −1.39]) and plasma p-tau217 with −3.06 mm³ per year (95% CI [−4.65, −1.48]). At autopsy, in clinical AD, Lewy body stage was associated with smaller baseline volume (−6.45 mm³ (95% CI [−10.98, −1.91])), and no pathology was associated with the atrophy rate.

In PD, SAA positivity was associated with smaller baseline volume, but CSF amyloid-β42 and p-tau181 were not associated with baseline volume or the atrophy rate. At autopsy, in the 62 participants with clinical Lewy body disease or PD, no pathology was associated with baseline volume after Holm adjustment, and the associations did not differ significantly from those in clinical AD.

### BF compared with the hippocampus

For every marker tested, BF and hippocampal or total gray matter atrophy rates did not differ significantly after Holm adjustment, in ADNI or at autopsy (Supplementary Table S8; Supplementary Figure S2). At baseline, the Lewy body stage association was larger for the BF than for the hippocampus and total gray matter.

### Sensitivity analyses

The CSF-model estimates for amyloid-β42 and p-tau181 were similar in participants scanned only at 3 T and with weights for dropout (Supplementary Tables S2 and S9). The SAA rate estimate was smaller in participants scanned only at 3 T. All three estimates were smaller in cognitively unimpaired and larger in cognitively impaired participants. Ch4 and Ch1–3 volume showed a similar pattern of associations (Supplementary Table S10).

## Discussion

In 2,968 participants from three cohorts, tau was the pathology most consistently associated with faster cholinergic BF atrophy when amyloid-β, tau and α-synuclein were considered together. CSF p-tau181, plasma p-tau217 and tau PET were each associated with faster BF atrophy after adjustment for the other pathologies, and these associations were larger in clinical AD. At autopsy, Braak stage was associated with smaller BF volume and analyzed alone, with faster atrophy. Amyloid-β associations were less consistent. α-Synuclein seeding and TDP-43 were associated with smaller BF volume, but their associations with faster atrophy were weaker or not detected. In PD, α-synuclein seeding was associated with smaller BF volume, while amyloid-β and tau markers were not associated with BF volume or atrophy. For every marker, the association with BF atrophy could not be distinguished from that with hippocampal or total gray matter atrophy.

The prominence of tau is consistent with the neuropathology of the nucleus basalis. Neurofibrillary tangles are present in cholinergic nucleus basalis neurons even in cognitively normal older people ^32^, and tau changes appear there from cortical neurofibrillary stage I and progress in parallel with the cortical stages ^33^. In AD, the density of tangles, but not of plaques, has been associated with the estimated loss of cortical cholinergic axons (reviewed in ^4^). In living people, an abnormal CSF p-tau to amyloid-β ratio ^12^, regional tau PET burden ^34^ and higher plasma total tau ^14^ have each been associated with progressive nucleus basalis or BF atrophy. Our study adds adjustment of each tau measure for amyloid-β and α-synuclein seeding, and the association of Braak stage at autopsy with the rate of BF atrophy. With the other pathologies in the model, the Braak rate estimate had a similar size to that for Braak stage alone but a wider interval, because Braak stage and CERAD score are correlated. Its loss of significance after Holm adjustment therefore does not suggest a different association. These estimates also do not show that plaques are irrelevant to cholinergic degeneration.

Not all studies agree. In a small ADNI autopsy sample, Braak stage was not significantly associated with BF volume ^35^. Among cognitively healthy 70-year-olds with normal CSF amyloid-β42, higher CSF tau was associated with larger BF volume ^36^. In a German multicenter cohort spanning normal cognition to AD dementia, high CSF p-tau was not significantly associated with BF atrophy over time ^15^. BF volume in that cohort showed no significant overall change during follow-up ^15^, which may have limited the power to detect differences in rate. Tau was also dichotomized in that study.

α-Synuclein pathology accumulates in Ch4 neurons in diffuse Lewy body disease (reviewed in ^4^), and seeding activity is high in the BF of brains with Lewy pathology ^37^. A cross-sectional study across BioFINDER and ADNI found smaller nucleus basalis volume in SAA-positive people ^8^. In NACC autopsy cases, posterior BF volume was smallest with mixed AD and Lewy body pathology ^17^. Our results agree for BF volume. SAA positivity in life, including in PD, and Lewy body stage at autopsy, were associated with smaller BF volume after accounting for amyloid-β and tau. The Lewy body stage association was not significant once TDP-43 was added.

The evidence for faster α-synuclein-related atrophy was weaker. The SAA association with the atrophy rate survived Holm adjustment in the CSF model only, was smaller in participants scanned only at 3 T, and was not detected in the PET model or in PPMI. Lewy body stage was not significantly associated with the atrophy rate. α-Synuclein-related BF loss may occur before the period observed here, so that SAA-positive people start follow-up with smaller volumes.

Alternatively, its association with the atrophy rate may be weaker than that of tau. Our data cannot distinguish these. The SAA has lower sensitivity for amygdala-predominant Lewy pathology ^38^, so some SAA-negative participants may have had Lewy pathology. This would bias the SAA estimates toward zero.

Amygdala TDP-43 was associated with smaller BF volume, but not significantly with faster atrophy. Earlier autopsy studies with MRI before death found BF volume reduced with limbic TDP-43, as with AD pathology, in ADNI ^18^ and, in NACC, Bayesian evidence for no difference between AD, limbic TDP-43 and mixed pathology ^19^. Those studies compared pathology groups on a single scan, whereas we entered TDP-43 together with the other pathologies. The NACC samples probably overlap. In 98 aged brains, BF TDP-43 was strongly associated with hippocampal sclerosis of aging, but not with AD or Lewy body neuropathology ^39^. Its association with BF volume may therefore reflect medial temporal degeneration that extends to the adjacent BF, and it may not be specific to cholinergic neurons. The rate estimate rested on 122 participants and had a wide interval.

In clinical AD, the associations of tau, CSF amyloid-β42 and α-synuclein seeding with faster atrophy were larger than in all participants. This fits the larger estimates in cognitively impaired participants. In PD, CSF amyloid-β42 and p-tau181 were not associated with BF volume or atrophy, but most participants with PD had a single scan and follow-up was short. At autopsy, the associations with baseline volume did not differ significantly between clinical AD and clinical Lewy body disease, but the Lewy body group was small (66 participants) and its atrophy rate could not be estimated. A cross-sectional study found greater BF atrophy with AD co-pathology in dementia with Lewy bodies ^40^. Whether AD co-pathology is also associated with faster BF atrophy in Lewy body disease, as reported for global and medial temporal atrophy ^41^, needs longer follow-up of people with Lewy body disease.

No marker showed a significantly different association with BF atrophy than with hippocampal or total gray matter atrophy. Earlier longitudinal studies also reported similar BF and hippocampal atrophy rates in healthy older people and very mild AD ^42^ and in amyloid-positive cognitively unimpaired adults ^43^. At baseline, Lewy body stage was more strongly associated with BF than with hippocampal or total gray matter volume. This contrast fits the α-synuclein findings but needs replication.

These results bear on how BF atrophy is used in research. MRI volume cannot distinguish neuronal shrinkage from cell loss ^44^. In one post-mortem MRI study of 28 donors, nucleus basalis volume was not significantly associated with cholinergic cell density ^45^. In AD, a cortical cholinergic deficit on PET correlated with posterior nucleus basalis volume but not with BF volume ^46^, and in PD, posterior nucleus basalis volume was associated with cholinergic PET binding ^47^. BF volume may therefore be a less specific marker of cholinergic degeneration than the volume of its posterior part. BF atrophy has also served as a trial outcome, with lower annualized rates on donepezil than on placebo in prodromal AD ^48^. In our cohorts, BF atrophy rates were most consistently associated with tau, and their associations could not be distinguished from those of hippocampal or global atrophy. Trials and studies that use BF atrophy as an outcome could therefore measure tau and compare BF with hippocampal and global change before attributing effects to the cholinergic system. Whether α-synuclein seeding predicts faster BF atrophy could be tested with earlier and longer follow-up.

### Study limitations

The study is observational, and the associations do not establish that any pathology causes BF atrophy. Changes in scanner and field strength affect regional volumes ^49^. The 3 T-only analysis addressed this in part and attenuated the SAA estimate. Dropout in ADNI is associated with poorer cognition ^50^. Weighted analyses gave similar estimates for amyloid-β42 and p-tau181, but they rest on the observed predictors of dropout. At autopsy, stages were rated at different centers, scans preceded death by several years, TDP-43 was assessed in a subset, and vascular pathology was nearly universal in the repeat-scan sample. Clinical subgroups were defined from clinical diagnosis, not from pathology or biomarkers. ADNI included no participants with PD and PPMI none with clinical AD, so the in-life subgroups also differ by cohort. Only NACC included both clinical groups. BF volume includes the medial septal and diagonal band nuclei as well as the nucleus basalis, which may dilute associations specific to one sector. The posterior BF lies close to the medial temporal lobe, so shared registration or segmentation error may contribute to the similar BF and hippocampal atrophy rates. Sex, as recorded by each cohort, was entered as a covariate, and the associations were not examined separately in women and men.

### Conclusions

Tau was the pathology most consistently associated with faster loss of the cholinergic BF after adjustment for amyloid-β and α-synuclein, and its associations were largest in clinical AD. α-Synuclein seeding was associated with smaller BF volume, including in PD, and TDP-43 was associated with smaller volume but not with faster loss. Because no association with BF atrophy differed from that with hippocampal or total gray matter atrophy, studies that use BF atrophy as an outcome should measure tau and compare BF change with medial temporal and global change.

## Acknowledgements

The authors thank the ADNI, NACC and PPMI participants, their families and the study teams. Data collection and sharing for this project was funded by the Alzheimer’s Disease Neuroimaging Initiative (ADNI) (National Institutes of Health Grant U01 AG024904) and DOD ADNI (Department of Defense award number W81XWH-12-2-0012). ADNI is funded by the National Institute on Aging, the National Institute of Biomedical Imaging and Bioengineering, and through generous contributions from the following: AbbVie, Alzheimer’s Association; Alzheimer’s Drug Discovery Foundation; Araclon Biotech; BioClinica, Inc.; Biogen; Bristol-Myers Squibb Company; CereSpir, Inc.; Cogstate; Eisai Inc.; Elan Pharmaceuticals, Inc.; Eli Lilly and Company; EuroImmun; F. Hoffmann-La Roche Ltd and its affiliated company Genentech, Inc.; Fujirebio; GE Healthcare; IXICO Ltd.; Janssen Alzheimer Immunotherapy Research & Development, LLC.; Johnson & Johnson Pharmaceutical Research & Development LLC.; Lumosity; Lundbeck; Merck & Co., Inc.; Meso Scale Diagnostics, LLC.; NeuroRx Research; Neurotrack Technologies; Novartis Pharmaceuticals Corporation; Pfizer Inc.; Piramal Imaging; Servier; Takeda Pharmaceutical Company; and Transition Therapeutics. The Canadian Institutes of Health Research is providing funds to support ADNI clinical sites in Canada. Private sector contributions are facilitated by the Foundation for the National Institutes of Health (www.fnih.org). The grantee organization is the Northern California Institute for Research and Education, and the study is coordinated by the Alzheimer’s Therapeutic Research Institute at the University of Southern California. ADNI data are disseminated by the Laboratory for Neuro Imaging at the University of Southern California.

The NACC database is funded by NIA/NIH Grant U24 AG072122. NACC data are contributed by the NIA-funded ADRCs: P30 AG062429 (PI James Brewer, MD, PhD), P30 AG066468 (PI Oscar Lopez, MD), P30 AG062421 (PI Teresa Gomez-Isla, MD), P30 AG066509 (PI Thomas Grabowski, MD), P30 AG066514 (PI Mary Sano, PhD), P30 AG066530 (PI Helena Chui, MD, Arthur Toga, PhD), P30 AG066507 (PI Marilyn Albert, PhD), P30 AG066444 (PI David Holtzman, MD), P30 AG066518 (PIs Lisa Silbert, MD, Kevin Duff, PhD), P30 AG066512 (PI Thomas Wisniewski, MD), P30 AG066462 (PI Scott Small, MD), P30 AG072979 (PI David Wolk, MD), P30 AG072972 (PIs Charles DeCarli, MD, Rachel Whitmer, PhD), P30 AG072976 (PI Andrew Saykin, PsyD), P30 AG072975 (PI Julie Schneider, MD, MS), P30 AG072978 (PI Ann McKee, MD), P30 AG072977 (PI Robert Vassar, PhD), P30 AG066519 (PI Joshua Grill, PhD), P30 AG062677 (PIs Brad Boeve, MD, Ronald Petersen, MD, PhD), P30 AG079280 (PI Jessica Langbaum, PhD), P30 AG062422 (PI Gil Rabinovici, MD), P30 AG066511 (PI Allan Levey, MD, PhD), P30 AG072946 (PI Linda Van Eldik, PhD), P30 AG062715 (PI Sanjay Asthana, MD, FRCP), P30 AG072973 (PI Russell Swerdlow, MD), P30 AG066506 (PIs Glenn Smith, PhD, ABPP, David Lowenstein, PhD, Ranjan Duara, MD), P30 AG066508 (PIs Stephen Strittmatter, MD, PhD, Christopher Van Dyck, MD), P30 AG066515 (PI Victor Henderson, MD, MS), P30 AG072947 (PI Suzanne Craft, PhD), P30 AG072931 (PI Henry Paulson, MD, PhD), P30 AG066546 (PIs Sudha Seshadri, MD, Gladys Maestre, MD, PhD), P30 AG086401 (PI Erik Roberson, MD, PhD), P30 AG086404 (PI Gary Rosenberg, MD), P30 AG086403 (PI Angela Jefferson, PhD), P30 AG072958 (PIs Heather Whitson, MD, Gwenn Garden, MD, PhD), P30 AG072959 (PI Jagan Pillai, MD, PhD), P30 AG092752 (Ihab Hajjar, MD, MS).

Data used in the preparation of this article were obtained on 2026-04-22 from the Parkinson’s Precision Medicine Initiative (PPMI) database (https://www.ppmi-info.org/access-data-specimens/download-data), RRID:SCR_006431. For up-to-date information on the study, visit https://www.ppmi-info.org/.

PPMI – a public-private partnership – is funded by the Michael J. Fox Foundation for Parkinson’s Research and funding partners, including AbbVie, Alamar Biosciences, Aligning Science Across Parkinson’s (ASAP), Arrowhead Pharma, Arvinas, AskBio, BIAL, BioArctic, Biohaven, BlueRock Therapeutics, Bristol Myers Squibb, Calico Labs, Capsida Biotherapeutics, Critical Path Institute, DaCapo Brainscience, Denali, Edmond J. Safra Foundation, Eli Lilly, Gain Therapeutics, GE Healthcare, Genentech, GSK, Insitro, Johnson & Johnson Innovative Medicine, Lundbeck, Merck, Neumora, Neuron23, Novartis, Olink, Regeneron, Roche, Sanofi, Tenvie, UCB, Vanqua Bio, Voyager Therapeutics, The Weston Family Foundation.

This work received no specific funding from any agency in the public, commercial or not-for-profit sectors.

## Author Contributions

AN contributed to the conception and design of the study; AN and ME contributed to the acquisition and analysis of data; AN contributed to drafting the text and preparing the figures. Investigators of the Alzheimer’s Disease Neuroimaging Initiative contributed to the design and implementation of the study or provided data but did not participate in the analysis or writing of this report; they are listed at https://adni.loni.usc.edu/wp-content/uploads/how_to_apply/ADNI_Acknowledgement_List.pdf.

## Data Availability

Participant-level ADNI data (adni.loni.usc.edu), NACC data (naccdata.org) and PPMI data (www.ppmi-info.org) are available to qualified investigators through each resource’s controlled-access process and are not redistributed. Aggregate results are provided in the Supplementary material.

Analysis code is available from the corresponding author on reasonable request. Reproduction requires approved access to the ADNI, NACC and PPMI data.

## Use of Artificial Intelligence

AI was not used in the design, data collection, analysis or interpretation of this research. An AI tool was used only for language editing of the manuscript.

