## Supplementary Material for "Associations of tau, amyloid-β, α-synuclein and TDP-43 pathologies with cholinergic basal forebrain atrophy in Alzheimer’s and Lewy body disease"


Contents: Supplementary Methods; Supplementary Tables S1–S10; Supplementary Figures S1–S2.

### Supplementary Methods

#### *Samples*

ADNI participants had a conclusive CSF SAA result, at least two usable scans on different days spanning at least one year, and complete age, sex, APOE, intracranial volume and diagnosis. Scans with documented processing failures and scans from days with both 1.5 T and 3 T acquisitions were excluded, and one scan per participant and day was kept (the one with the best image quality rating). NACC participants were autopsied and had a CAT12-processed scan passing quality control; follow-up scans were on or before death, with field strength recorded in the NACC MRI file. PPMI participants were prodromal or had PD, with a conclusive SAA result without discordance and at least two usable scans spanning at least one year; 0.7 T scans were excluded. The PPMI PD sample comprised participants enrolled with PD who had at least one usable scan, a conclusive SAA result, and CSF amyloid-β42 and p-tau181 within one year of the first scan.

#### *Clinical diagnosis and subgroups*

ADNI clinical diagnosis was taken from the visit nearest the SAA sample. Of 23 PPMI participants with tau PET, 4 had a usable MRI scan, too few to analyze; PPMI amyloid PET was not available to us.

Subgroups were assigned at the assessment nearest each participant's first analyzed scan, within 365 days. In ADNI, from the diagnostic summary nearest the scan, MCI entered the clinical AD subgroup when Alzheimer's disease was recorded as its cause, and dementia when Alzheimer's disease was recorded as the cause of dementia (in ADNI-1, when Alzheimer's dementia was recorded). In PPMI, participants enrolled with PD formed the PD subgroup. In NACC, from the Uniform Data Set visit nearest the scan, MCI or dementia with Alzheimer's disease as a presumptive cause and no Lewy body or PD label formed the clinical AD group, and PD at any cognitive stage or MCI or dementia with Lewy body disease as a presumptive cause formed the clinical Lewy body disease or PD group.

In the clinical AD subgroup, the primary ADNI models were refitted with cognitive stage at the same assessment (cognitively unimpaired, MCI or dementia) in place of clinical diagnosis, entered with its interaction with time. Continuous markers kept the standardization of the full sample, so estimates share one scale with the main models. Holm adjustment was applied within the subgroup to the six marker × time terms. In the PD subgroup, SAA, CSF amyloid-β42 and p-tau181 were entered together. Participants with a single scan inform baseline volume, and marker × time estimates rest on the 126 participants with repeat scans. In NACC, the autopsy models were refitted within each clinical group without a diagnosis covariate, with Holm adjustment within each group over the first-scan pathology terms; a binary covariate with fewer than five participants in either category was left out of that group's model. Participants of either group were also analyzed together with pathology × group terms (Lewy body minus AD). The atrophy rate was estimated in clinical AD only.

The primary NACC autopsy models and the Ch4 and Ch1–3 analyses excluded the 11 autopsied participants linked to an ADNI participant; the single-pathology, TDP-43 and specificity analyses kept them.

##### *Models and covariates*

The ADNI tau PET model entered SAA, continuous amyloid PET (Centiloid) and tau PET SUVR in the form of the primary models.

The NACC first-scan model was adjusted for age at scan, sex, total intracranial volume, scan-to-death interval and field strength. The NACC rate model was adjusted for age and scan-to-death interval at the first scan (each with time), sex, intracranial volume and time-varying field strength. The PPMI prodromal model was adjusted for age and prodromal group (each with time), sex, APOE ε4 (with a missing-genotype category), intracranial volume, and field strength and manufacturer where these varied. The PPMI PD model used the same covariates without prodromal group. Participants missing an exposure or covariate were excluded from that model (complete-case analysis); the number analyzed is given for each model.

##### *Marker standardization*

Continuous fluid markers and tau PET SUVR were log-transformed, Centiloid was left untransformed, and all were expressed per SD, with amyloid-β42 and amyloid-β42/40 reversed so that higher values indicate more amyloid pathology. ADNI markers were standardized within each analysis sample, and PPMI CSF across all measurements within assay project.

##### *Specificity and sensitivity analyses*

Specificity was tested in stacked models of basal forebrain (BF), hippocampal and total gray matter volume, each standardized to a reference group, estimating the difference between the BF and each comparator for every marker. Hippocampal volume in NACC came from the CAT12 neuromorphometrics labels. Sensitivity analyses repeated the primary models in participants scanned only at 3 T, by cognitive status, with inverse-probability-of-retention weights (two-stage slope models), and for Ch4 and Ch1–3 volume.

##### *Models*

Time was measured in years from each participant's first usable scan, and continuous covariates were centered at the sample mean of the first scan. Mixed models were fitted by restricted maximum likelihood with Satterthwaite degrees of freedom. For the stacked specificity models, each volume was standardized to the first-scan mean and SD of a reference group (ADNI: SAA-negative, cognitively unimpaired, amyloid-negative participants of the same sample; NACC: participants with Braak stage 0–II and no Lewy body pathology), and region-specific fixed effects were estimated with random intercepts and slopes for each participant and region. Trajectory figures stop at the last annual bin with at least 20 SAA-positive participants under follow-up (ADNI) or at least 10 participants per group (NACC).

##### *ADNI–NACC overlap*

Scans of the two cohorts were compared on acquisition date and on total intracranial, gray matter and white matter volume. A same-date pair with each volume within 1% (or identical to 0.01 mL) linked two participants. Chance matches were estimated by repeating the matching with ADNI dates shifted by ±7, ±14, ±21 and ±28 days.

##### *Biomarker measurement details*

ADNI CSF amyloid-β42 and p-tau181 were measured with Roche Elecsys immunoassays on a cobas e 601 analyzer (ADNI methods document UPENNBIOMK Elecsys, 2023), in the lumbar puncture nearest the SAA sample within 90 days. Amyloid-β42 values above the 1,700 pg/mL upper technical limit, which the ADNI document restricts to exploratory use, were set to 1,700 pg/mL, and p-tau181 values below 8 pg/mL to 8 pg/mL. Plasma p-tau217 and amyloid-β42/40 were measured on the Fujirebio Lumipulse G1200 (ADNI methods document UPENN plasma Fujirebio/Quanterix, 2026), using each participant's first draw. In the ADSP-PHC files, Centiloids are derived with tracer-specific equations (ADSP-PHC PET methods document, 2026). Amyloid status (Table 1) used PET within two years of the SAA sample, otherwise CSF. The tau PET model used the amyloid PET scan nearest the SAA sample within two years (florbetapir, florbetaben or Pittsburgh compound B) and the flortaucipir meta-temporal SUVR, a volume-weighted composite of the entorhinal, amygdala, parahippocampal, fusiform, inferior temporal and middle temporal regions referenced to inferior cerebellar gray matter.

PPMI CSF amyloid-β42 and p-tau181 came from biospecimen projects 125 and 159 (University of Pennsylvania, Roche Elecsys) and 283 (National Centralized Repository for Alzheimer's Disease and Related Dementias [NCRAD], Indiana University, Fujirebio Lumipulse G1200), as recorded in the PPMI biospecimen analysis files. Values were standardized within project across all PPMI measurements, using the sample within 90 days of the SAA sample (in the PD sample, the sample nearest the first scan within one year).

**Supplementary Table S1. Biomarker and neuropathology definitions**

| Cohort | Measure | Assay or source | Use in this study |
| --- | --- | --- | --- |
| ADNI | CSF α-synuclein SAA | Amprion seed amplification assay, triplicate | First conclusive sample; detected = positive |
| ADNI | CSF amyloid-β42, p-tau181 | Roche Elecsys, cobas e 601, ADNI Biomarker Core (University of Pennsylvania) | Lumbar puncture within 90 days of SAA; amyloid-β42 capped at 1,700 pg/mL; p-tau181 floored at 8 pg/mL |
| ADNI | Plasma p-tau217, amyloid-β42/40 | Fujirebio Lumipulse G1200 (University of Pennsylvania) | First draw |
| ADNI | Amyloid PET | ADSP-PHC harmonized Centiloid (florbetapir, florbetaben or PiB), positivity ≥ 25 | Status (Table 1): within 2 years of SAA, else CSF; continuous Centiloid within 2 years of SAA (tau PET model) |
| ADNI | Tau PET | ADSP-PHC flortaucipir meta-temporal SUVR (inferior cerebellar gray matter reference) | Log meta-temporal SUVR standardized within the model sample; within 2 years of SAA |
| NACC | Neuropathology | NACC neuropathology form | Braak, CERAD, Thal, Lewy body stage, amygdala TDP-43, vascular, HS, CAA |
| PPMI | CSF SAA | Amprion | First conclusive sample |
| PPMI | CSF amyloid-β42, p-tau181 | Roche Elecsys, University of Pennsylvania (projects 125, 159); Fujirebio Lumipulse G1200, NCRAD, Indiana University (project 283) | Standardized within project; within 90 days of SAA (prodromal sample) or 1 year of the first scan (PD sample) |

Abbreviations: ADNI = Alzheimer's Disease Neuroimaging Initiative; NACC = National Alzheimer's Coordinating Center; PPMI = Parkinson's Precision Medicine Initiative; CSF = cerebrospinal fluid; SAA = seed amplification assay; PET = positron emission tomography. ADSP-PHC, Alzheimer's Disease Sequencing Project Phenotype Harmonization Consortium; CAA, cerebral amyloid angiopathy; HS, hippocampal sclerosis; SUVR, standardized uptake value ratio.

**Supplementary Table S2. ADNI primary models and their annual-change estimates by cognitive status and in participants scanned only at 3 T (BF volume, $mm^3$; × time, $mm^3$ per year)**

| Analysis | Term | n | Estimate [95% CI] | p | Holm p |
|---|---|---|---|---|---|
| Primary, CSF sample | SAA positive | 1249 | −10.62 [−16.88, −4.36] | <0.001 | |
| Primary, CSF sample | CSF amyloid-β42, lower (per SD) | 1249 | −5.23 [−8.47, −2.00] | 0.002 | |
| Primary, CSF sample | CSF p-tau181 (per SD) | 1249 | −1.33 [−4.25, 1.58] | 0.369 | |
| Primary, CSF sample | SAA positive × time | 1249 | −1.54 [−2.43, −0.65] | <0.001 | <0.001 |
| Primary, CSF sample | CSF amyloid-β42, lower (per SD) × time | 1249 | −1.22 [−1.63, −0.81] | <0.001 | <0.001 |
| Primary, CSF sample | CSF p-tau181 (per SD) × time | 1249 | −1.47 [−1.86, −1.09] | <0.001 | <0.001 |
| Cognitively unimpaired, CSF sample | SAA positive × time | 456 | −0.81 [−1.95, 0.33] | 0.163 | 0.163 |
| Cognitively unimpaired, CSF sample | CSF amyloid-β42, lower (per SD) × time | 456 | −1.02 [−1.58, −0.47] | <0.001 | 0.001 |
| Cognitively unimpaired, CSF sample | CSF p-tau181 (per SD) × time | 456 | −0.84 [−1.39, −0.29] | 0.003 | 0.006 |
| Cognitively impaired, CSF sample | SAA positive × time | 793 | −2.65 [−3.94, −1.36] | <0.001 | <0.001 |
| Cognitively impaired, CSF sample | CSF amyloid-β42, lower (per SD) × time | 793 | −1.64 [−2.20, −1.07] | <0.001 | <0.001 |
| Cognitively impaired, CSF sample | CSF p-tau181 (per SD) × time | 793 | −2.07 [−2.60, −1.54] | <0.001 | <0.001 |
| 3 T only, CSF sample | SAA positive × time | 953 | −0.52 [−1.52, 0.48] | 0.308 | 0.308 |
| 3 T only, CSF sample | CSF amyloid-β42, lower (per SD) × time | 953 | −1.15 [−1.61, −0.70] | <0.001 | <0.001 |
| 3 T only, CSF sample | CSF p-tau181 (per SD) × time | 953 | −1.54 [−1.96, −1.11] | <0.001 | <0.001 |

| | | | | | |
|---|---|---|---|---|---|
| Primary, plasma sample | SAA positive | 340 | −14.49 [−27.19, −1.79] | 0.025 | |
| Primary, plasma sample | Plasma amyloid-β42/40, lower (per SD) | 340 | 3.81 [−1.51, 9.14] | 0.160 | |
| Primary, plasma sample | Plasma p-tau217 (per SD) | 340 | −7.52 [−14.05, −0.98] | 0.024 | |
| Primary, plasma sample | SAA positive × time | 340 | −1.64 [−3.38, 0.10] | 0.064 | 0.128 |
| Primary, plasma sample | Plasma amyloid-β42/40, lower (per SD) × time | 340 | 0.12 [−0.42, 0.65] | 0.664 | 0.664 |
| Primary, plasma sample | Plasma p-tau217 (per SD) × time | 340 | −1.68 [−2.55, −0.80] | <0.001 | <0.001 |
| Cognitively unimpaired, plasma sample | SAA positive × time | 152 | −0.64 [−3.00, 1.71] | 0.587 | 0.587 |
| Cognitively unimpaired, plasma sample | Plasma amyloid-β42/40, lower (per SD) × time | 152 | −0.51 [−1.25, 0.22] | 0.162 | 0.325 |
| Cognitively unimpaired, plasma sample | Plasma p-tau217 (per SD) × time | 152 | −1.33 [−2.59, −0.07] | 0.039 | 0.117 |
| Cognitively impaired, plasma sample | SAA positive × time | 188 | −4.14 [−6.68, −1.59] | 0.002 | 0.003 |
| Cognitively impaired, plasma sample | Plasma amyloid-β42/40, lower (per SD) × time | 188 | 0.67 [−0.16, 1.51] | 0.112 | 0.112 |
| Cognitively impaired, plasma sample | Plasma p-tau217 (per SD) × time | 188 | −2.98 [−4.16, −1.80] | <0.001 | <0.001 |
| 3 T only, plasma sample | SAA positive × time | 279 | −1.64 [−3.76, 0.48] | 0.128 | 0.256 |
| 3 T only, plasma sample | Plasma amyloid-β42/40, lower (per SD) × time | 279 | −0.24 [−1.15, 0.67] | 0.602 | 0.602 |
| 3 T only, plasma sample | Plasma p-tau217 (per SD) × time | 279 | −2.00 [−3.03, −0.97] | <0.001 | <0.001 |

Abbreviations: ADNI = Alzheimer's Disease Neuroimaging Initiative; CSF = cerebrospinal fluid; SAA = seed amplification assay; PET = positron emission tomography; CI = confidence interval. Holm p is adjusted within each analysis over its × time terms; for the primary rows, adjustment across the six primary × time terms is in the main text.

**Supplementary Table S3. ADNI tau PET model: SAA, amyloid PET (Centiloid) and tau PET (meta-temporal SUVR) entered together (BF volume, $mm^3$; × time, $mm^3$ per year)**

| Model | Term | n | Estimate [95% CI] | p |
|---|---|---|---|---|
| SAA + amyloid PET + tau PET | SAA+ vs SAA− | 381 | −16.51 [−29.08, −3.93] | 0.010 |
| SAA + amyloid PET + tau PET | Amyloid PET Centiloid (per SD) | 381 | −3.21 [−9.56, 3.13] | 0.319 |
| SAA + amyloid PET + tau PET | Tau PET SUVR (per SD) | 381 | −3.88 [−10.35, 2.60] | 0.240 |
| SAA + amyloid PET + tau PET | SAA+ vs SAA− × time | 381 | −0.37 [−1.74, 1.00] | 0.599 |
| SAA + amyloid PET + tau PET | Amyloid PET Centiloid (per SD) × time | 381 | −0.09 [−0.74, 0.56] | 0.787 |
| SAA + amyloid PET + tau PET | Tau PET SUVR (per SD) × time | 381 | −2.00 [−2.75, −1.24] | <0.001 |

Abbreviations: ADNI = Alzheimer's Disease Neuroimaging Initiative; SAA = seed amplification assay; PET = positron emission tomography; SD = standard deviation; CI = confidence interval. Not part of the primary Holm family; covariates as in the primary models. SUVR, standardized uptake value ratio.

**Supplementary Table S4. NACC neuropathology and BF volume on the first scan, all participants with baseline MRI (Figure 3a)**

| Analysis | Outcome | Term | n | Estimate [95% CI] | p | Holm p |
| --- | --- | --- | --- | --- | --- | --- |
| Each pathology alone | BF | Braak stage (per stage) | 722 | −9.77 [−11.40, −8.14] | <0.001 | <0.001 |
| Each pathology alone | BF | CERAD score (per category) | 733 | −12.81 [−16.18, −9.44] | <0.001 | <0.001 |
| Each pathology alone | BF | Thal phase (per phase) | 607 | −6.97 [−9.64, −4.29] | <0.001 | <0.001 |
| Each pathology alone | BF | Lewy body stage (per stage) | 723 | −7.59 [−10.70, −4.48] | <0.001 | <0.001 |
| Each pathology alone | BF | Amygdala TDP-43 (present) | 474 | −28.34 [−36.06, −20.61] | <0.001 | |
| Pathologies together, with TDP-43 | BF | Braak stage (per stage) | 464 | −9.13 [−12.53, −5.74] | <0.001 | |
| Pathologies together, with TDP-43 | BF | CERAD score (per category) | 464 | 0.28 [−5.90, 6.47] | 0.929 | |
| Pathologies together, with TDP-43 | BF | Lewy body stage (per stage) | 464 | −3.51 [−7.81, 0.78] | 0.109 | |
| Pathologies together, with TDP-43 | BF | Amygdala TDP-43 (present) | 464 | −23.31 [−32.75, −13.87] | <0.001 | |
| Pathologies together, with TDP-43 | BF | Vascular pathology (present) | 464 | 16.33 [−19.20, 51.86] | 0.368 | |

Abbreviations: NACC = National Alzheimer's Coordinating Center; CI = confidence interval; BF = basal forebrain. Ordinary least squares with standard errors clustered by center, adjusted for age at scan, sex, intracranial volume, scan-to-death interval and field strength.

**Supplementary Table S5. NACC neuropathology and BF volume and annual change, participants with repeat scans (Figure 3; $mm^3$; × time, $mm^3$ per year)**

| Analysis | Outcome | Term | n | Estimate [95% CI] | p | Descriptive only |
| --- | --- | --- | --- | --- | --- | --- |
| Each pathology alone | BF | Braak stage (per stage) | 180 | −6.30 [−10.47, −2.12] | 0.003 | |
| Each pathology alone | BF | Braak stage (per stage) × time | 180 | −1.63 [−2.31, −0.95] | <0.001 | |
| Each pathology alone | BF | CERAD score (per category) | 181 | −5.12 [−11.86, 1.61] | 0.135 | |
| Each pathology alone | BF | CERAD score (per category) × time | 181 | −1.99 [−3.09, −0.89] | <0.001 | |
| Each pathology alone | BF | Thal phase (per phase) | 155 | −3.19 [−7.78, 1.40] | 0.172 | |
| Each pathology alone | BF | Thal phase (per phase) × time | 155 | −1.32 [−2.04, −0.60] | <0.001 | |
| Each pathology alone | BF | Lewy body stage (per stage) | 179 | −7.24 [−14.64, 0.16] | 0.055 | yes |
| Each pathology alone | BF | Lewy body stage (per stage) × time | 179 | −1.25 [−2.45, −0.04] | 0.043 | yes |
| Each pathology alone | BF | Amygdala TDP-43 (present) | 123 | −32.64 [−55.26, −10.01] | 0.005 | |
| Each pathology alone | BF | Amygdala TDP-43 (present) × time | 123 | −2.70 [−5.86, 0.46] | 0.093 | |
| Pathologies together, with TDP-43 | BF | Braak stage (per stage) | 122 | −7.24 [−17.08, 2.59] | 0.147 | yes |

| | | | | | | |
|---|---|---|---|---|---|---|
| Pathologies together, with TDP-43 | BF | CERAD score (per category) | 122 | 7.49 [−8.43, 23.42] | 0.353 | yes |
| Pathologies together, with TDP-43 | BF | Lewy body stage (per stage) | 122 | −5.00 [−14.82, 4.82] | 0.315 | yes |
| Pathologies together, with TDP-43 | BF | Amygdala TDP-43 (present) | 122 | −28.32 [−51.70, −4.93] | 0.018 | yes |
| Pathologies together, with TDP-43 | BF | Vascular pathology (present) | 122 | 4.01 [−64.01, 72.03] | 0.907 | yes |
| Pathologies together, with TDP-43 | BF | Braak stage (per stage) × time | 122 | −1.84 [−3.17, −0.51] | 0.007 | yes |
| Pathologies together, with TDP-43 | BF | CERAD score (per category) × time | 122 | 0.95 [−1.13, 3.04] | 0.366 | yes |
| Pathologies together, with TDP-43 | BF | Lewy body stage (per stage) × time | 122 | −0.48 [−1.74, 0.77] | 0.445 | yes |
| Pathologies together, with TDP-43 | BF | Amygdala TDP-43 (present) × time | 122 | −1.28 [−4.30, 1.75] | 0.403 | yes |
| Pathologies together, with TDP-43 | BF | Vascular pathology (present) × time | 122 | −1.48 [−7.77, 4.81] | 0.635 | yes |

Abbreviations: NACC = National Alzheimer's Coordinating Center; CI = confidence interval; BF = basal forebrain. Linear mixed models with random intercepts and slopes. Categories with fewer than 10 participants are descriptive only.

**Supplementary Table S6. PPMI prodromal participants: SAA, CSF amyloid-β42 and p-tau181 entered together**

| Model | Term | n (SAA+/SAA−) | Estimate [95% CI] | p |
|---|---|---|---|---|
| PPMI prodromal | SAA positive | 202 (81/121) | −5.74 [−20.90, 9.43] | 0.457 |
| PPMI prodromal | CSF amyloid-β42, lower (per SD) | 202 (81/121) | −0.43 [−7.34, 6.49] | 0.904 |
| PPMI prodromal | CSF p-tau181 (per SD) | 202 (81/121) | 3.32 [−4.04, 10.69] | 0.374 |
| PPMI prodromal | SAA positive × time | 202 (81/121) | −0.71 [−5.75, 4.33] | 0.782 |
| PPMI prodromal | CSF amyloid-β42, lower (per SD) × time | 202 (81/121) | −0.78 [−2.59, 1.02] | 0.394 |
| PPMI prodromal | CSF p-tau181 (per SD) × time | 202 (81/121) | −1.79 [−3.79, 0.21] | 0.079 |

Abbreviations: PPMI = Parkinson's Precision Medicine Initiative; SAA = seed amplification assay; CI = confidence interval. The PPMI PD sample is in Supplementary Table S7.

**Supplementary Table S7. Clinical subgroups: clinical AD in ADNI and NACC, clinical Lewy body disease or PD in NACC, and PD in PPMI (BF volume, $mm^3$; × time, $mm^3$ per year)**

| Cohort and model | Subgroup | Term | n | Estimate [95% CI] | p | Holm p |
| --- | --- | --- | --- | --- | --- | --- |
| ADNI CSF sample | Clinical AD | SAA+ vs SAA− × time | 745 | −2.25 [−3.53, −0.97] | <0.001 | 0.002 |
| ADNI CSF sample | Clinical AD | CSF amyloid-β42, lower (per SD) × time | 745 | −1.66 [−2.23, −1.09] | <0.001 | <0.001 |
| ADNI CSF sample | Clinical AD | CSF p-tau181 (per SD) × time | 745 | −1.93 [−2.47, −1.39] | <0.001 | <0.001 |
| ADNI plasma sample | Clinical AD | SAA+ vs SAA− × time | 142 | −3.56 [−7.02, −0.10] | 0.044 | 0.088 |
| ADNI plasma sample | Clinical AD | Plasma amyloid-β42/40, lower (per SD) × time | 142 | 0.93 [−2.21, 4.06] | 0.559 | 0.559 |
| ADNI plasma sample | Clinical AD | Plasma p-tau217 (per SD) × time | 142 | −3.06 [−4.65, −1.48] | <0.001 | <0.001 |
| NACC autopsy, first scan | Clinical AD | Braak stage (per stage) | 325 | −7.46 [−15.50, 0.59] | 0.069 | 0.139 |
| NACC autopsy, first scan | Clinical AD | CERAD score (per category) | 325 | −0.03 [−11.32, 11.26] | 0.995 | 0.995 |
| NACC autopsy, first scan | Clinical AD | Lewy body stage (per stage) | 325 | −6.45 [−10.98, −1.91] | 0.005 | 0.016 |
| NACC autopsy, first scan | Clinical LB or PD | Braak stage (per stage) | 62 | −5.14 [−9.94, −0.34] | 0.036 | 0.108 |
| NACC autopsy, first scan | Clinical LB or PD | CERAD score (per category) | 62 | 4.39 [−3.28, 12.06] | 0.262 | 0.262 |
| NACC autopsy, first scan | Clinical LB or PD | Lewy body stage (per stage) | 62 | −8.68 [−19.39, 2.04] | 0.113 | 0.225 |
| NACC autopsy, first scan | LB minus AD | Braak stage (per stage) | 387 | −3.69 [−13.63, 6.25] | 0.466 | 0.933 |
| NACC autopsy, first scan | LB minus AD | CERAD score (per category) | 387 | 10.48 [0.04, 20.93] | 0.049 | 0.147 |
| NACC autopsy, first scan | LB minus AD | Lewy body stage (per stage) | 387 | −0.81 [−13.10, 11.48] | 0.897 | 0.933 |
| NACC autopsy, | Clinical | Braak stage (per stage) | 56 | −0.77 [−5.51, 3.98] | 0.744 | 1.000 |

| | | | | | | |
|---|---|---|---|---|---|---|
| repeat scans | AD | × time | | | | |
| NACC autopsy, repeat scans | Clinical AD | CERAD score (per category) × time | 56 | −0.19 [−8.09, 7.71] | 0.961 | 1.000 |
| NACC autopsy, repeat scans | Clinical AD | Lewy body stage (per stage) × time | 56 | 1.82 [−1.75, 5.40] | 0.305 | 0.916 |
| PPMI | PD | SAA+ vs SAA− | 764 | −13.83 [−26.45, −1.21] | 0.032 | |
| PPMI | PD | CSF amyloid-β42, lower (per SD) | 764 | −1.99 [−6.08, 2.11] | 0.342 | |
| PPMI | PD | CSF p-tau181 (per SD) | 764 | −0.40 [−4.79, 3.99] | 0.859 | |
| PPMI | PD | SAA+ vs SAA− × time | 764 | −1.47 [−10.20, 7.26] | 0.732 | |
| PPMI | PD | CSF amyloid-β42, lower (per SD) × time | 764 | 0.12 [−2.68, 2.92] | 0.932 | |
| PPMI | PD | CSF p-tau181 (per SD) × time | 764 | −0.19 [−3.01, 2.64] | 0.895 | |

Abbreviations: ADNI = Alzheimer's Disease Neuroimaging Initiative; NACC = National Alzheimer's Coordinating Center; PPMI = Parkinson's Precision Medicine Initiative; CSF = cerebrospinal fluid; SAA = seed amplification assay; CERAD = Consortium to Establish a Registry for Alzheimer's Disease; CI = confidence interval. Clinical AD: MCI or dementia due to Alzheimer's disease; clinical LB or PD: PD at any cognitive stage, or MCI or dementia with Lewy bodies; both from the diagnosis nearest the first scan, within 365 days. PD (PPMI): participants enrolled with PD. In ADNI clinical AD, cognitive stage replaces diagnosis as covariate. NACC models enter Braak stage, CERAD score, Lewy body stage and vascular pathology together; vascular pathology was left out within the groups because fewer than five participants had none. LB minus AD is the pathology × group term in participants of either group. Holm p is adjusted within each subgroup over the × time terms (ADNI) or the first-scan pathology terms (NACC). The NACC atrophy rate could not be estimated in clinical LB or PD (5 participants with repeat scans and all pathologies rated). In PD (PPMI), × time estimates rest on the 126 participants with repeat scans.

**Supplementary Table S8. BF compared with hippocampal and total gray matter volume, stacked standardized models**

| Sample | Contrast | Estimate [95% CI], SD | p |
| --- | --- | --- | --- |
| ADNI CSF | SAA positive: BF minus hippocampus, annual change | −0.004 [−0.025, 0.017] | 0.697 |
| ADNI CSF | SAA positive: BF minus total gray matter, annual change | −0.006 [−0.027, 0.014] | 0.530 |
| ADNI CSF | CSF amyloid-β42, lower (per SD): BF minus hippocampus, annual change | 0.007 [−0.003, 0.017] | 0.151 |
| ADNI CSF | CSF amyloid-β42, lower (per SD): BF minus total gray matter, annual change | −0.007 [−0.016, 0.003] | 0.156 |
| ADNI CSF | CSF p-tau181 (per SD): BF minus hippocampus, annual change | 0.001 [−0.008, 0.010] | 0.821 |
| ADNI CSF | CSF p-tau181 (per SD): BF minus total gray matter, annual change | −0.005 [−0.014, 0.004] | 0.265 |
| ADNI plasma | SAA positive: BF minus hippocampus, annual change | 0.004 [−0.036, 0.043] | 0.859 |
| ADNI plasma | SAA positive: BF minus total gray matter, annual change | −0.011 [−0.049, 0.027] | 0.565 |
| ADNI plasma | Plasma amyloid-β42/40, lower (per SD): BF minus hippocampus, annual change | −0.004 [−0.016, 0.009] | 0.579 |
| ADNI plasma | Plasma amyloid-β42/40, lower (per SD): BF minus total gray matter, annual change | 0.001 [−0.011, 0.013] | 0.877 |
| ADNI plasma | Plasma p-tau217 (per SD): BF minus hippocampus, annual change | 0.021 [0.001, 0.041] | 0.041 |
| ADNI plasma | Plasma p-tau217 (per SD): BF minus total gray matter, annual change | −0.004 [−0.023, 0.015] | 0.680 |
| NACC repeat scans | Braak stage (per stage): BF minus hippocampus, annual change | 0.007 [−0.005, 0.019] | 0.277 |
| NACC repeat scans | Braak stage (per stage): BF minus total gray matter, annual change | −0.002 [−0.014, 0.010] | 0.782 |

| | | | |
|---|---|---|---|
| NACC repeat scans | CERAD score (per category): BF minus hippocampus, annual change | 0.011 [−0.008, 0.031] | 0.257 |
| NACC repeat scans | CERAD score (per category): BF minus total gray matter, annual change | −0.004 [−0.024, 0.015] | 0.673 |
| NACC repeat scans | Lewy body stage (per stage): BF minus hippocampus, annual change | −0.003 [−0.025, 0.019] | 0.788 |
| NACC repeat scans | Lewy body stage (per stage): BF minus total gray matter, annual change | −0.005 [−0.027, 0.017] | 0.651 |
| NACC repeat scans | Amygdala TDP-43 (present): BF minus hippocampus, annual change | 0.017 [−0.040, 0.074] | 0.548 |
| NACC repeat scans | Amygdala TDP-43 (present): BF minus total gray matter, annual change | −0.010 [−0.067, 0.047] | 0.740 |
| NACC first scan | Braak stage (per stage): BF minus hippocampus, first scan | 0.023 [−0.016, 0.063] | 0.248 |
| NACC first scan | Braak stage (per stage): BF minus total gray matter, first scan | −0.040 [−0.063, −0.017] | <0.001 |
| NACC first scan | Lewy body stage (per stage): BF minus hippocampus, first scan | −0.068 [−0.100, −0.035] | <0.001 |
| NACC first scan | Lewy body stage (per stage): BF minus total gray matter, first scan | −0.062 [−0.093, −0.030] | <0.001 |

Abbreviations: ADNI = Alzheimer's Disease Neuroimaging Initiative; NACC = National Alzheimer's Coordinating Center; SD = standard deviation; CI = confidence interval; BF = basal forebrain. Negative values indicate a larger association, or faster loss, in the BF than in the comparator.

**Supplementary Table S9. ADNI dropout: two-stage slope models, unweighted and weighted by inverse probability of retention**

| Sample | Model | Term | n | Estimate [95% CI], $mm^3$ per year | p |
|---|---|---|---|---|---|
| CSF | Unweighted | SAA positive | 1249 | −1.47 [−2.80, −0.15] | 0.029 |
| CSF | Unweighted | CSF amyloid-β42, lower (per SD) | 1249 | −0.98 [−1.65, −0.30] | 0.005 |
| CSF | Unweighted | CSF p-tau181 (per SD) | 1249 | −1.56 [−2.19, −0.92] | <0.001 |
| CSF | Weighted | SAA positive | 1249 | −1.62 [−2.96, −0.28] | 0.017 |
| CSF | Weighted | CSF amyloid-β42, lower (per SD) | 1249 | −0.84 [−1.55, −0.14] | 0.019 |
| CSF | Weighted | CSF p-tau181 (per SD) | 1249 | −1.57 [−2.22, −0.92] | <0.001 |
| Plasma | Unweighted | SAA positive | 340 | −2.25 [−4.93, 0.44] | 0.101 |
| Plasma | Unweighted | Plasma amyloid-β42/40, lower (per SD) | 340 | −0.28 [−1.13, 0.58] | 0.525 |
| Plasma | Unweighted | Plasma p-tau217 (per SD) | 340 | −0.68 [−1.99, 0.64] | 0.313 |
| Plasma | Weighted | SAA positive | 340 | −2.56 [−5.17, 0.05] | 0.054 |
| Plasma | Weighted | Plasma | 340 | −0.25 [−1.24, 0.74] | 0.622 |

| | | | | | |
| --- | --- | --- | --- | --- | --- |
| | | amyloid-β42/40, lower (per SD) | | | |
| Plasma | Weighted | Plasma p-tau217 (per SD) | 340 | −0.93 [−2.24, 0.37] | 0.161 |

Abbreviations: ADNI = Alzheimer's Disease Neuroimaging Initiative; CI = confidence interval. Retention, MRI follow-up of at least 4 years. Standardized differences at baseline, retained minus other participants: CSF sample, age −0.20, male sex −0.17, APOE ε4 carrier −0.28, cognitive impairment −0.58, SAA positive −0.19, CSF amyloid-β −0.40, CSF p-tau −0.24, baseline basal forebrain volume 0.39; plasma sample, age 0.11, male sex −0.22, APOE ε4 carrier −0.14, cognitive impairment −0.29, SAA positive −0.20, plasma amyloid-β −0.02, plasma p-tau −0.14, baseline basal forebrain volume 0.25.

**Supplementary Table S10. Ch4 and Ch1–3 volume: annual change in the primary ADNI models and first-scan volume in NACC**

| Model | Outcome | Term | n | Estimate [95% CI], $mm^3$ | Estimate [95% CI], SD | p |
|---|---|---|---|---|---|---|
| ADNI CSF | Ch4 | SAA positive × time | 1249 | −1.03 [−1.60, −0.46] | −0.023 [−0.036, −0.010] | <0.001 |
| ADNI CSF | Ch4 | CSF amyloid-β42, lower (per SD) × time | 1249 | −0.85 [−1.11, −0.58] | −0.019 [−0.025, −0.013] | <0.001 |
| ADNI CSF | Ch4 | CSF p-tau181 (per SD) × time | 1249 | −1.00 [−1.25, −0.75] | −0.023 [−0.028, −0.017] | <0.001 |
| ADNI CSF | Ch1–3 | SAA positive × time | 1249 | −0.49 [−0.82, −0.16] | −0.019 [−0.031, −0.006] | 0.004 |
| ADNI CSF | Ch1–3 | CSF amyloid-β42, lower (per SD) × time | 1249 | −0.36 [−0.51, −0.20] | −0.014 [−0.019, −0.008] | <0.001 |
| ADNI CSF | Ch1–3 | CSF p-tau181 (per SD) × time | 1249 | −0.44 [−0.59, −0.30] | −0.017 [−0.022, −0.011] | <0.001 |
| ADNI plasma | Ch4 | SAA positive × time | 340 | −1.08 [−2.18, 0.01] | −0.025 [−0.050, 0.000] | 0.053 |

| | | | | | | |
|---|---|---|---|---|---|---|
| ADNI plasma | Ch4 | Plasma amyloid-β42/40, lower (per SD) × time | 340 | 0.11 [−0.21, 0.44] | 0.003 [−0.005, 0.010] | 0.491 |
| ADNI plasma | Ch4 | Plasma p-tau217 (per SD) × time | 340 | −1.15 [−1.70, −0.59] | −0.027 [−0.039, −0.014] | <0.001 |
| ADNI plasma | Ch1–3 | SAA positive × time | 340 | −0.51 [−1.18, 0.16] | −0.020 [−0.047, 0.007] | 0.137 |
| ADNI plasma | Ch1–3 | Plasma amyloid-β42/40, lower (per SD) × time | 340 | 0.02 [−0.19, 0.23] | 0.001 [−0.008, 0.009] | 0.871 |
| ADNI plasma | Ch1–3 | Plasma p-tau217 (per SD) × time | 340 | −0.50 [−0.84, −0.17] | −0.020 [−0.033, −0.007] | 0.004 |
| NACC first scan | Ch4 | Braak stage (per stage) | 696 | −6.84 [−9.02, −4.66] | −0.146 [−0.192, −0.100] | <0.001 |
| NACC first scan | Ch4 | CERAD score (per | 696 | 0.51 [−3.59, 4.61] | 0.011 [−0.077, 0.098] | 0.808 |

| | | | | | | |
|---|---|---|---|---|---|---|
| | | category) | | | | |
| NACC first scan | Ch4 | Lewy body stage (per stage) | 696 | −3.55 [−5.86, −1.24] | −0.076 [−0.125, −0.027] | 0.003 |
| NACC first scan | Ch1–3 | Braak stage (per stage) | 696 | −2.93 [−4.55, −1.31] | −0.108 [−0.167, −0.048] | <0.001 |
| NACC first scan | Ch1–3 | CERAD score (per category) | 696 | 0.19 [−2.46, 2.85] | 0.007 [−0.090, 0.104] | 0.887 |
| NACC first scan | Ch1–3 | Lewy body stage (per stage) | 696 | −1.42 [−2.70, −0.15] | −0.052 [−0.099, −0.005] | 0.029 |

Abbreviations: CI = confidence interval; SD = standard deviation; BF = basal forebrain. Estimates are per baseline SD of each outcome in the model sample.

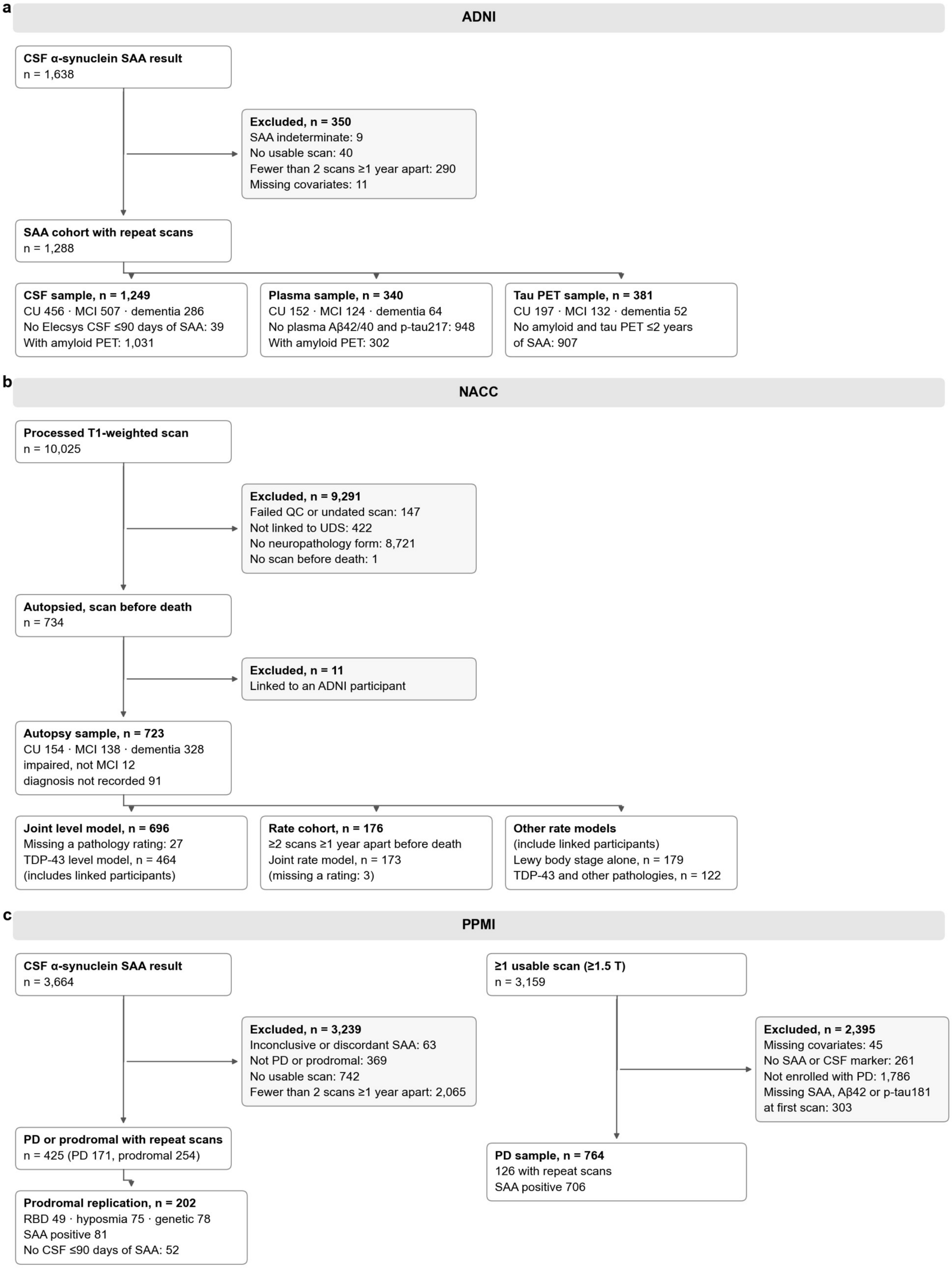

a
ADNI
CSF α-synuclein SAA result
n = 1,638
Excluded, n = 350
SAA indeterminate: 9
No usable scan: 40
Fewer than 2 scans ≥1 year apart: 290
Missing covariates: 11
SAA cohort with repeat scans
n = 1,288
CSF sample, n = 1,249
CU 456 · MCI 507 · dementia 286
No Elecsys CSF ≤90 days of SAA: 39
With amyloid PET: 1,031
Plasma sample, n = 340
CU 152 · MCI 124 · dementia 64
No plasma Aβ42/40 and p-tau217: 948
With amyloid PET: 302
Tau PET sample, n = 381
CU 197 · MCI 132 · dementia 52
No amyloid and tau PET ≤2 years
of SAA: 907
b
NACC
Processed T1-weighted scan
n = 10,025
Excluded, n = 9,291
Failed QC or undated scan: 147
Not linked to UDS: 422
No neuropathology form: 8,721
No scan before death: 1
Autopsied, scan before death
n = 734
Excluded, n = 11
Linked to an ADNI participant
Autopsy sample, n = 723
CU 154 · MCI 138 · dementia 328
impaired, not MCI 12
diagnosis not recorded 91
Joint level model, n = 696
Missing a pathology rating: 27
TDP-43 level model, n = 464
(includes linked participants)
Rate cohort, n = 176
≥2 scans ≥1 year apart before death
Joint rate model, n = 173
(missing a rating: 3)
Other rate models
(include linked participants)
Lewy body stage alone, n = 179
TDP-43 and other pathologies, n = 122
c
PPMI
CSF α-synuclein SAA result
n = 3,664
Excluded, n = 3,239
Inconclusive or discordant SAA: 63
Not PD or prodromal: 369
No usable scan: 742
Fewer than 2 scans ≥1 year apart: 2,065
PD or prodromal with repeat scans
n = 425 (PD 171, prodromal 254)
Prodromal replication, n = 202
RBD 49 · hyposmia 75 · genetic 78
SAA positive 81
No CSF ≤90 days of SAA: 52
≥1 usable scan (≥1.5 T)
n = 3,159
Excluded, n = 2,395
Missing covariates: 45
No SAA or CSF marker: 261
Not enrolled with PD: 1,786
Missing SAA, Aβ42 or p-tau181
at first scan: 303
PD sample, n = 764
126 with repeat scans
SAA positive 706

**Supplementary Figure S1. Participant flow. Participants at each selection step and in each analysis sample in (a) ADNI, (b) NACC and (c) PPMI. Participants can be in more than one ADNI sample. Diagnosis is at the first scan, as in Table 1. Quality control removed scans without field strength or manufacturer, failed processing, or acquired on a day with both 1.5 T and 3 T scans. In ADNI, CSF was matched to the SAA sample within 90 days and amyloid and tau PET within two years; plasma was each participant's first draw. In the PPMI PD sample, CSF was matched to the first scan within one year. Abbreviations: CU, cognitively unimpaired; MCI, mild cognitive impairment; QC, quality control; RBD, rapid eye movement sleep behavior disorder; UDS, Uniform Data Set.**

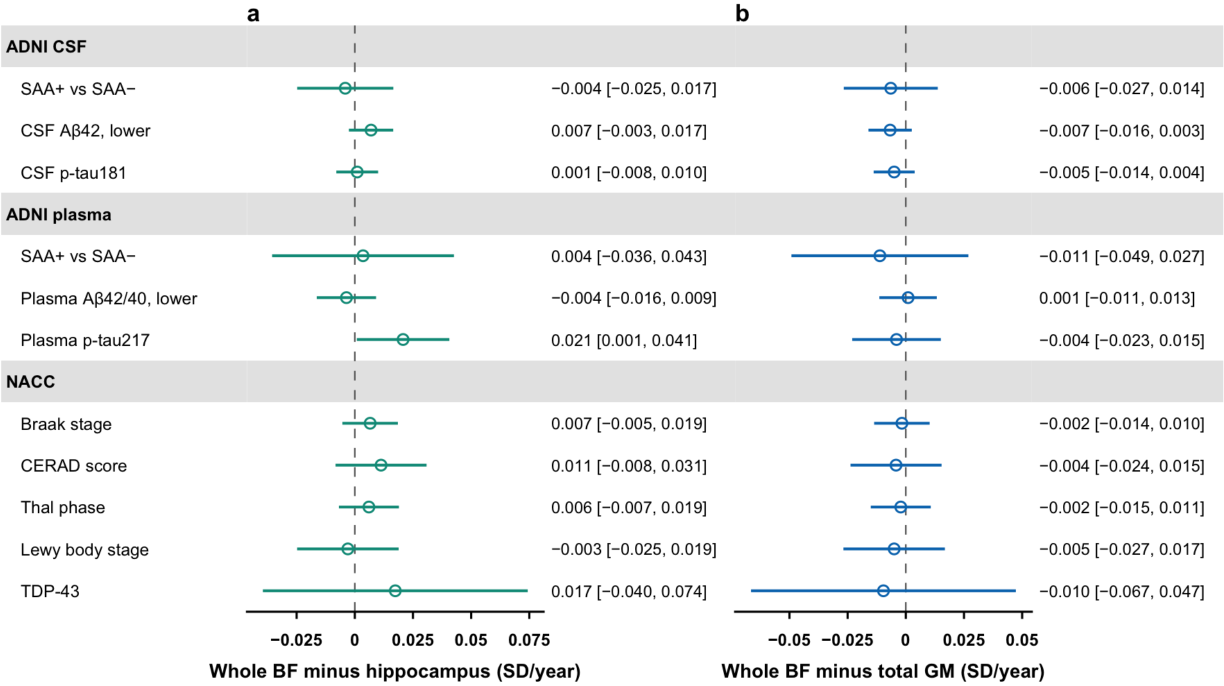


**Supplementary Figure S2. BF compared with the hippocampus and total gray matter.** Differences in annual change between BF and (**a**) the hippocampus or (**b**) total gray matter, in reference-group SD per year, from stacked models. Negative values indicate faster BF loss.

### Supplementary References

References for methods named in the main-text Methods: STROBE reporting guideline (S1); ADNI (S2); NACC Neuropathology Data Set (S3); symmetric diffeomorphic registration (S4); MNI ICBM 2009c template (S5); FreeSurfer (S6); ComBat harmonization (S7); α-synuclein seed amplification assay (S8); Centiloid scale (S9); NIA-AA neuropathology guidelines (S10); Braak staging (S11); Thal amyloid phase (S12); Lewy body stage (2005 consortium criteria) (S13); PPMI cerebrospinal fluid Elecsys assays (S14); lme4 (S15); lmerTest (S16); inverse probability weighting (S17).


S1. von Elm E, Altman DG, Egger M, et al. The Strengthening the Reporting of Observational Studies in Epidemiology (STROBE) statement: guidelines for reporting observational studies. Lancet 2007;370:1453-1457.

S2. Weiner MW, Kanoria S, Miller MJ, et al. Overview of Alzheimer's Disease Neuroimaging Initiative and future clinical trials. Alzheimers Dement 2024;21:e14321.

S3. Besser LM, Kukull WA, Teylan MA, et al. The revised National Alzheimer's Coordinating Center's Neuropathology Form-available data and new analyses. J Neuropathol Exp Neurol 2018;77:717-726.

S4. Avants B, Epstein C, Grossman M, Gee J. Symmetric diffeomorphic image registration with cross-correlation: Evaluating automated labeling of elderly and neurodegenerative brain. Med Image Anal 2008;12:26-41.

S5. Fonov V, Evans AC, Botteron K, et al. Unbiased average age-appropriate atlases for pediatric studies. Neuroimage 2011;54:313-327.

S6. Fischl B. FreeSurfer. Neuroimage 2012;62:774-781.

S7. Fortin J-P, Cullen N, Sheline YI, et al. Harmonization of cortical thickness measurements across scanners and sites. Neuroimage 2018;167:104-120.

S8. Concha-Marambio L, Pritzkow S, Shahnawaz M, et al. Seed amplification assay for the detection of pathologic alpha-synuclein aggregates in cerebrospinal fluid. Nat Protoc 2023;18:1179-1196.

S9. Klunk WE, Koeppe RA, Price JC, et al. The Centiloid Project: Standardizing quantitative amyloid plaque estimation by PET. Alzheimers Dement 2015;11:1-15.e1-4.

S10. Montine TJ, Phelps CH, Beach TG, et al. National Institute on Aging-Alzheimer's Association guidelines for the neuropathologic assessment of Alzheimer's disease: a practical approach. Acta Neuropathol 2012;123:1-11.

S11. Braak H, Braak E. Neuropathological stageing of Alzheimer-related changes. Acta Neuropathol 1991;82:239-259.

S12. Thal DR, Rüb U, Orantes M, Braak H. Phases of Aβ-deposition in the human brain and its relevance for the development of AD. Neurology 2002;58:1791-1800.

S13. McKeith IG, Dickson DW, Lowe J, et al. Diagnosis and management of dementia with Lewy bodies: Third report of the DLB consortium. Neurology 2005;65:1863-1872.

S14. Irwin DJ, Fedler J, Coffey CS, et al. Evolution of Alzheimer's Disease Cerebrospinal Fluid Biomarkers in Early Parkinson's Disease. Ann Neurol 2020;88:574-587.

S15. Bates D, Mächler M, Bolker B, Walker S. Fitting linear mixed-effects models using lme4. J Stat Softw 2015;67:1-48.

S16. Kuznetsova A, Brockhoff PB, Christensen RHB. lmerTest package: tests in linear mixed effects models. J Stat Softw 2017;82:1-26.

S17. Seaman SR, White IR. Review of inverse probability weighting for dealing with missing data. Stat Methods Med Res 2013;22:278-295.
